# Quantity, Timing, and Variability in Physical Activity and Sleep as Predictors of Depression in the Context of Autistic and Non-Autistic Adults

**DOI:** 10.64898/2026.12.08.26369982

**Authors:** Youngjun Lee, Lindsay Master, Pin-Wei Chen, Abigail Salem, Morgan McDonald, Jonathan A. Mitchell

**Affiliations:** Division of Gastroenterology, Hepatology and Nutrition, Department of Pediatrics, Children’s Hospital of Philadelphia, Philadelphia, PA, USA; Annenberg Extended Reality Lab, University of Pennsylvania, Philadelphia, PA, USA; Data Science and Biostatistics Unit, Department of Biomedical and Health Informatics, Children’s Hospital of Philadelphia, Philadelphia, PA, USA; Department of Pediatrics, Perelman School of Medicine, University of Pennsylvania, Philadelphia, PA, USA

**Keywords:** autism, adults, depression, physical activity, sleep, wearable devices

## Abstract

Autistic adults experience high rates of depression, but whether wearable-measured physical activity (PA) and sleep relate to depression similarly in autistic and non-autistic adults is unknown. Using All of Us Research Program data (N = 8,669 adults; 2% autistic; 68.9% female; mean 831 monitored nights), we examined 17 Fitbit-derived measures of PA and sleep quantity, timing, and variability. Linear regression models associated these metrics with Patient Health Questionnaire-9 (PHQ-9) total score, adjusting for covariates. Cross-validated least absolute shrinkage and selection operator (LASSO) regression identified the non-redundant measures, which were then tested for effect moderation by autism status. Fifteen measures were associated with depressive symptoms; in rank order LASSO selected variability of total sleep time (β=0.95; 95% CI: 0.85, 1.06), daily steps (β=−0.67; 95% CI: −0.78, −0.56), variability of first activity time (β=0.66; 95% CI: 0.55, 0.77), sleep midpoint (β=0.60; 95% CI: 0.50, 0.71), variability of sedentary time (β=0.55; 95% CI: 0.44, 0.65), and sedentary time (β=0.48; 95% CI: 0.37, 0.59). No moderation by autism status was detected. More daily steps, less sedentary time, earlier sleep timing, and more regular sleep, activity, and sedentary patterns are potential targets to improve depressive symptoms in autistic and non-autistic adults.

**Lay Abstract:** Autistic adults are more likely than other adults to have depression. Research in the general population, mostly based on questionnaires, suggests that people who move more, sleep enough, and keep regular routines have fewer depression symptoms. It is not known whether this holds for wearable-estimated sleep and physical activity patterns in autistic adults, because no study has compared autistic and non-autistic adults using years of wearable data.

We analyzed data from the All of Us Research Program. More than 8,600 adults, 165 of them autistic, shared their Fitbit data (on average for more than 2 years) and filled out a depression questionnaire. From the Fitbit data, we measured how much people moved and slept, when they were active and asleep, and how much these metrics changed from day to day.

Of the 17 activity and sleep metrics included, 15 were associated with depression symptoms. After a statistical method removed overlap between the measures, six of them stood out. Adults who took more steps per day, spent less time sitting, went to bed and got up earlier, and kept more regular sleep, activity, and sitting patterns from day to day had fewer depression symptoms. Night-to-night changes in how long people slept were the most strongly linked to these symptoms. We found no clear evidence that these links differed for autistic adults.

In conclusion, increasing daily steps, reducing sitting time, keeping earlier sleep times, and developing regular routines could be tested as ways to support mental health, including for autistic adults.

## INTRODUCTION

In the U.S. an estimated 9% to 17% of adults have depression (Brody & Hughes, 2025). Depression is especially prevalent among autistic people (Hudson et al., 2019; Lai et al., 2019), with pooled estimates among autistic adults of 23% current and 37% lifetime prevalence (Hollocks et al., 2019). In autistic adults, depression is linked to lower quality of life (Oakley, Tillmann, et al., 2021), and autistic people have much higher rates of suicidal ideation and suicide attempts than the general population (Newell et al., 2023; Nock et al., 2008). Yet studies of risk and protective factors for depression in autistic adults have rarely included non-autistic comparison groups (Hedley et al., 2018; Sicimoğlu et al., 2026), so it is unclear whether modifiable factors operate similarly in autistic and non-autistic people.

Sufficient levels and regular patterns of physical activity (PA) and sleep are linked to reduced depressive symptoms in non-autistic adults. Guidelines recommend 150–300 minutes per week of moderate-intensity activity or an equivalent amount of moderate-to-vigorous physical activity (MVPA) (Bull et al., 2020; Piercy et al., 2018), and higher self-reported PA has been associated with lower odds of incident depression (Schuch et al., 2018). There are no guidelines for the timing and regularity of PA, but emerging evidence links both to depression. In the UK Biobank, earlier PA timing was associated with a lower risk of incident depression than later, midday–afternoon timing (Tian et al., 2025). However, few studies have assessed if day-to-day regularity of PA is associated with depression; in one week-long study of 66 people, irregular activity was linked to more avoidant, depression-related behavior (Yokoyama et al., 2023).

Adults are recommended to sleep at least 7 hours per night (Watson et al., 2015), and both short and long sleep duration are associated with depression (Zhai et al., 2015). Formal guidelines on the timing and regularity of sleep are emerging (Ross et al., 2020; Sletten et al., 2023), and the sleep health framework encourages investigation of these aspects of sleep beyond duration (Buysse, 2014). Among ≈240,000 UK Biobank participants, a self-reported “definite” evening chronotype, relative to a “definite” morning chronotype, was associated with a 45% higher risk of incident depression (Wang et al., 2026). In addition, a prospective accelerometer study found that more regular sleepers (Sleep Regularity Index ≥ 71) had a 38% lower risk of depression compared to more irregular sleepers (Sleep Regularity Index ≤ 51), even among those meeting recommended sleep durations (Li et al., 2025).

Given these data, there is growing evidence that the quantity, timing, and regularity of PA and sleep are potential intervention targets for depression. However, PA and sleep often differ in autistic adults. There is evidence from 14 days of actigraphy and sleep diary data that autistic adults sleep less than non-autistic adults (Baker & Richdale, 2015). In a 3-week wrist accelerometry study of 318 autistic adults and 130 non-autistic family members, autism was associated with lower PA, greater day-to-day variability in sedentary and light activity, less sleep, and later timing of sleep onset (Weissenkampen et al., 2026). Sleep problems are also common in autism (Morgan et al., 2020) and insomnia has been identified as part of the interconnected pathways to depression in autistic adults (Richdale et al., 2023). In contrast, the timing and regularity of PA and sleep have rarely been examined in autistic adults. Further, studies using wearable-assessed sleep and PA metrics in autistic adults have used small samples or monitoring periods of days to weeks (Baker & Richdale, 2015; Limoges et al., 2005; Weissenkampen et al., 2026).

Few studies have examined the quantity, timing, and regularity of PA and sleep together or used data reduction to identify which of these metrics matter most for depression, and none has compared these associations between autistic and non-autistic adults. Using long-term wearable data from autistic and non-autistic adults in the All of Us (AoU) Research Program, we aimed to determine (1) whether quantity, timing, and variability of sleep and PA metrics were associated with depressive symptoms; (2) which of these metrics were most important with respect to depression; and (3) whether autism status moderated the associations of the most important metrics. We hypothesized that lower PA, shorter sleep, later PA and sleep timing, and greater variability in PA and sleep would each be associated with greater depressive symptom severity, that a subset would rank as most important, and that one or more of these associations would be weaker in autistic adults.

## METHODS

### Study Design and Data Source

This cross-sectional study used electronic health record (EHR), survey and wearable data from the AoU Research Program, a nationwide U.S. cohort that emphasizes groups underrepresented in biomedical research (All of Us Research Program Investigators, 2019). Participants were included if they had a photoplethysmography-enabled Fitbit device linked to their AoU record, met wearable data quality and completeness thresholds, completed at least 7 of the 9 Patient Health Questionnaire-9 (PHQ-9) items, and had complete covariate data. Analyses used Controlled Tier v8 data (C2024Q3R8) in the AoU Researcher Workbench, accessed under the institutional Data Use and Registration Agreement between the Children’s Hospital of Philadelphia and the AoU Research Program. Data were de-identified, and no additional institutional review board approval was required.

### Depression Assessment

Depressive symptoms were measured with the PHQ-9, administered in an AoU participant survey between May and September 2020. The PHQ-9 is a nine-item self-report measure of depressive symptoms over the past 2 weeks; items are rated from 0 (“not at all”) to 3 (“nearly every day”) and summed (Kroenke et al., 2001). Participants with < 7 items completed were excluded (N = 32,909), following guidance that a total score should not be calculated when three or more items are missing (American Psychiatric Association, 2022; Arrieta et al., 2017). For participants with more than one administration, the earliest was used. Depression was defined as a PHQ-9 total score ≥ 10, a cut-point for at least moderate symptoms with 88% sensitivity and specificity for major depression (Kroenke et al., 2001).

### Fitbit Data

AoU Fitbit data come from participants who shared data from their own device or received a device through the Wearables Enhancing All of Us Research (WEAR) program, which was designed to diversify the sample (Bailey et al., 2025; Patten et al., 2026). Quality control followed Bailey et al. (2025): implausible days and nights were excluded (Supplementary Table S1), and a valid day required at least 20 hours of wear time. For our analysis, PA metrics were computed over valid days and we required at least 30 days of data to be included. Sleep metrics were computed over main sleep periods of at least 3 hours, and participants needed at least 30 such nights on valid days. Since social jet lag was included, participants also needed at least 8 weekday and 4 weekend nights. The median first and last valid days of Fitbit data collected were July 2019 and September 2023. The Fitbit sleep and PA metrics were averaged over each participant’s full record. Of all participants, 52.8% had valid days both before and after their PHQ-9 data collection date, and the remaining 47.2% had valid days only before or only after it. Overall, 44.9% had at least one valid day within 30 days of their PHQ-9 data collection date.

### Physical Activity Quantity, Timing, and Regularity Metrics

All PA and sleep measures are defined in Supplementary Table S2. PA quantity was assessed through steps per day, MVPA, and sedentary behavior. MVPA is the sum of Fitbit-classified moderate (3.0 to <6.0 metabolic equivalents of task [METs]) and vigorous (≥6.0 METs) minutes per day, and sedentary time was minutes per day below 1.5 METs (Semanik et al., 2020).

Timing of PA was assessed by first activity time, the clock time of the first minute with steps after the estimated wake time each day, and by peak activity time, the start of the 1-hour clock interval with the most steps each day, which is analogous to the acrophase of a fitted 24-hour rhythm (Cornelissen, 2014; Minaeva et al., 2020). Both are expressed in decimal hours for analyses (e.g., 7:15 AM = 7.25). Regularity of PA was assessed by calculating the standard deviations (SD) of steps per day, MVPA, sedentary time, first activity time, and peak activity time across valid days.

### Sleep Duration, Timing, and Regularity Metrics

Quantity of sleep was assessed as Fitbit’s total sleep time (TST) for the main sleep period with wake after sleep onset excluded. Timing of sleep was assessed through bedtime, wake time, sleep midpoint, and social jet lag, with clock times expressed as decimal hours from midnight for analyses (e.g., 22:30 = −1.5; 07:30 = 7.5). Bedtime and wake time were the start and end of each night’s main sleep record (Supplementary Table S1), and sleep midpoint was the time halfway between them. Social jet lag was the weekend minus the weekday sleep midpoint, with positive values indicating a later midpoint on weekends (e.g., 03:00 minus 02:00 yields 1 hour) (Roenneberg et al., 2012; Wittmann et al., 2006). Friday and Saturday nights were weekend nights, and each night was assigned to the evening on which it began (Supplementary Table S1). Regularity of sleep was assessed by calculating the SDs of bedtime, wake time, sleep midpoint, and TST across valid nights.

### Autism Identification

Autistic participants were identified from EHR data. Specifically, diagnoses of autism spectrum disorder and related pervasive developmental disorders were identified using International Classification of Diseases 10 (ICD-10) codes: F84.0, F84.1, F84.5, F84.8, or F84.9, or ICD-9 code 299. Complete details are given in Supplementary Table S2.

### Covariates

Covariates were age (years), sex at birth (male or female), race/ethnicity (Hispanic or Latino of any race; non-Hispanic White, Black or African American, Asian, or more than one population; or another race/ethnicity), education (high school or less, some college, college graduate, or advanced degree), annual household income (<$35,000, $35,000–$74,999, $75,000– $149,999, or ≥$150,000), smoking status (never, former, or current), past-year alcohol use (none, monthly or less, 2–4 times per month, or ≥2 times per week), body mass index (BMI; median of recorded values), and Fitbit engagement duration (≤180, 181–365, or >365 days). Age, sex, race/ethnicity, and socioeconomic status are associated with PA, sleep, and depression (Cavaillès et al., 2025; Fan et al., 2026; Lorant et al., 2003; Troiano et al., 2008), and smoking, alcohol use, and higher BMI are associated with depression (Boden & Fergusson, 2011; Fluharty et al., 2017; Luppino et al., 2010). Engagement duration was included because longer-term Fitbit users contributed more data and may monitor their sleep and PA more closely, which in turn could impact their adherence to guidelines. Participants with missing data on sex at birth, race/ethnicity, education, or household income (n = 624) or on smoking status, alcohol use, or BMI (n = 578) were excluded.

### Statistical Analysis

Sample characteristics were described by autism status. Each of the 17 predictors was standardized (z-scored) and tested in separate models, using linear regression for PHQ-9 total score and logistic regression for depression (yes/no), adjusted for autism status and the covariates. Models for timing and regularity predictors also included the corresponding quantity metric to determine whether these associations were independent of overall quantity (e.g., steps per day when SD of steps was the main exposure, and TST for the sleep timing and regularity measures). Benjamini–Hochberg false discovery rate (FDR) correction was applied across the 17 predictors for each outcome (Benjamini & Hochberg, 1995).

We next examined Pearson correlations among the 17 metrics and used least absolute shrinkage and selection operator (LASSO) regression to identify the subset carrying non-redundant information about depression (Tibshirani, 1996). A logistic LASSO model for depression (glmnet; Friedman et al., 2010) included all 17 standardized predictors, with autism status and the other covariates unpenalized. We used 10-fold cross-validation stratified by autism status and repeated it over 50 random splits; within each set of nine training folds, the penalty was tuned by fivefold cross-validation with the one-standard-error rule (Supplementary Table S5). Predictors with a non-zero coefficient in at least 5 of the 10 folds in at least half of the splits were carried forward, and discrimination was summarized as the mean area under the receiver operating characteristic curve (AUC) in the held-out folds.

Finally, for the LASSO-selected predictors, we added predictor × autism interaction terms to the linear and logistic models to test whether associations differed between autistic and non-autistic adults. Interaction p-values were FDR-corrected across the selected predictors for each outcome. The same models were also fit separately in autistic and non-autistic adults to obtain group-specific estimates.

In a sensitivity analysis, we repeated the LASSO selection step with generalized additive model selection (GAMSEL), implemented in the R package gamsel (Chouldechova & Hastie, 2015). This approach is similar to LASSO, but allows each predictor to be entered as either a linear or a non-linear term. We used the same cross-validation scheme and the default settings of the gamsel package (Supplementary Table S6).

All tests were two-sided (α = 0.05) and analyses were performed in R (version 4.6.1) within a secure AoU Workbench.

## RESULTS

### Sample Characteristics

The analytic sample comprised 8,669 adults, of whom 165 were autistic (Table 1). The mean age was 58 years, and most were female (68.9%) and identified as non-Hispanic White (78.6%). Autistic and non-autistic adults did not differ on any demographic, socioeconomic, health, Fitbit engagement, PA, or sleep variable. For example, median daily steps were 7,212 in non-autistic and 6,923 in autistic adults; mean TST was 6.7 hours in both groups, and the mean sleep midpoint was 3:18 AM in non-autistic and 3:11 AM in autistic adults. Autistic adults had higher mean PHQ-9 total scores (6.5 vs. 5.5) and a higher prevalence of depression (27.3% vs. 19.6%).

**Table 1.** Characteristics of the PHQ-9 Analytic Sample.

| **Variable** | **Non-autistic**<br>(N = 8,504) | **Autistic**<br>(N = 165) | **P-value** |
|---|---|---|---|
| **Demographics** |  |  |  |
| Age, years, mean (SD) | 58.12 (15.53) | 57.53 (15.41) | 0.625 |
| Male sex at birth, N (%) | 2649 (31.2%) | 49 (29.7%) | 0.753 |
| Non-Hispanic White, N (%)<sup>d</sup> | 6678 (78.5%) | 139 (84.2%) | 0.419 |
| Education, N (%) |  |  | 0.975 |
| Some college or less (combined)<sup>d</sup> | 2427 (28.5%) | 46 (27.9%) |  |
| College graduate | 2703 (31.8%) | 55 (33.3%) |  |
| Advanced degree | 3374 (39.7%) | 64 (38.8%) |  |
| Household income, N (%) |  |  | 0.488 |
| <\$35,000 | 1518 (17.9%) | 22 (13.3%) |  |
| \$35,000–\$74,999 | 2266 (26.6%) | 45 (27.3%) |  |
| \$75,000–\$149,999 | 3012 (35.4%) | 61 (37.0%) |  |
| ≥\$150,000 | 1708 (20.1%) | 37 (22.4%) |  |
| **Health Characteristics** |  |  |  |
| Former or current smoking, N (%)<sup>d</sup> | 2996 (35.2%) | 52 (31.5%) | 0.576 |
| Alcohol use, past year, N (%) |  |  | 0.971 |
| None | 1354 (15.9%) | 25 (15.2%) |  |
| Monthly or less | 2518 (29.6%) | 51 (30.9%) |  |
| 2–4 times/month | 1909 (22.4%) | 38 (23.0%) |  |
| ≥2 times/week | 2723 (32.0%) | 51 (30.9%) |  |
| BMI, kg/m<sup>2</sup>, mean (SD) | 29.17 (6.93) | 29.54 (7.26) | 0.511 |
| **Fitbit Engagement** |  |  |  |
| Engagement duration > 365 days, N (%)<sup>d</sup> | 4932 (58.0%) | 96 (58.2%) | 0.994 |
| Nights monitored, mean (SD) | 831.05 (819.11) | 827.00 (842.89) | 0.951 |
| **Physical Activity** |  |  |  |
| Steps, no./day, median [IQR]<sup>b</sup> | 7212 [5228, 9610] | 6923 [5116, 9200] | 0.305 |
| Variability in daily steps, no./day, mean (SD) | 3186.08 (1454.25) | 3058.25 (1288.71) | 0.210 |
| Time of first activity, decimal hours<sup>a</sup>, mean (SD) | 7.35 (1.48) | 7.25 (1.37) | 0.334 |
| Variability in time of first activity, hours, mean (SD) | 1.40 (0.78) | 1.37 (0.65) | 0.553 |
| Time of peak activity, decimal hours<sup>a</sup>, mean (SD) | 13.04 (1.74) | 13.07 (1.59) | 0.862 |
| Variability in time of peak activity, hours, mean (SD) | 3.97 (0.83) | 3.95 (0.68) | 0.764 |
| MVPA, min/day<sup>c</sup>, mean (SD) | 38.00 (31.82) | 38.56 (32.33) | 0.826 |
| Variability in MVPA, min/day, mean (SD) | 37.38 (20.55) | 37.40 (18.52) | 0.990 |
| Sedentary behavior, min/day, mean (SD) | 695.24 (110.41) | 694.42 (111.72) | 0.926 |
| Variability in sedentary behavior, min/day, mean (SD) | 143.47 (48.26) | 141.30 (47.00) | 0.558 |
| **Sleep** |  |  |  |
| Bedtime, decimal hours<sup>a</sup>, mean (SD) | -0.57 (1.41) | -0.69 (1.40) | 0.263 |
| Variability in bedtime, hours, mean (SD) | 1.51 (0.83) | 1.51 (0.74) | 0.993 |
| Wake time, decimal hours<sup>a</sup>, mean (SD) | 7.17 (1.43) | 7.08 (1.32) | 0.343 |
| Variability in wake time, hours, mean (SD) | 1.56 (0.87) | 1.57 (0.81) | 0.888 |
| Sleep midpoint, decimal hours<sup>a</sup>, mean (SD) | 3.30 (1.33) | 3.19 (1.29) | 0.273 |
| Variability in sleep midpoint, hours, mean (SD) | 1.22 (0.63) | 1.23 (0.58) | 0.958 |
| TST, hours, mean (SD) | 6.70 (0.80) | 6.74 (0.81) | 0.541 |
| Variability in TST, hours, mean (SD) | 1.30 (0.43) | 1.31 (0.40) | 0.879 |
| Social jet lag, hours, mean (SD) | 0.47 (0.58) | 0.52 (0.54) | 0.236 |
| **Depression Outcomes** |  |  |  |
| PHQ-9, total score, mean (SD) | 5.49 (5.41) | 6.54 (5.54) | 0.017 |
| Depression (PHQ-9≥10), N (%) | 1663 (19.6%) | 45 (27.3%) | 0.018 |

*<sup>a</sup> Hours from midnight (negative = before midnight). <sup>b</sup> Non-normal distribution. <sup>c</sup> Fitbit fairly plus very active minutes. <sup>d</sup> One row or combined categories, to avoid reporting counts of 1–20 (All of Us policy). P-values: Welch's t-test, Wilcoxon rank-sum test (steps), or chi-squared test. BMI = body mass index; IQR = interquartile range; MVPA = moderate-to-vigorous physical activity; PHQ-9 = Patient Health Questionnaire-9; SD = standard deviation; TST = total sleep time.*

### PA Associations With Depressive Symptoms

Higher daily step count and MVPA were associated with lower total scores and odds of depression (Table 2). For example, a 1 SD increase in daily step count was associated with a 0.67-point lower PHQ-9 score (β = −0.67; 95% CI: −0.78, −0.56) and 26% lower odds of depression (odds ratio [OR] = 0.74; 95% CI: 0.69, 0.80). In contrast, more sedentary time was associated with a 0.48-point higher depression total score (β = 0.48; 95% CI: 0.37, 0.59) and 21% increased odds of depression (OR = 1.21; 95% CI: 1.14, 1.29).

**Table 2.**
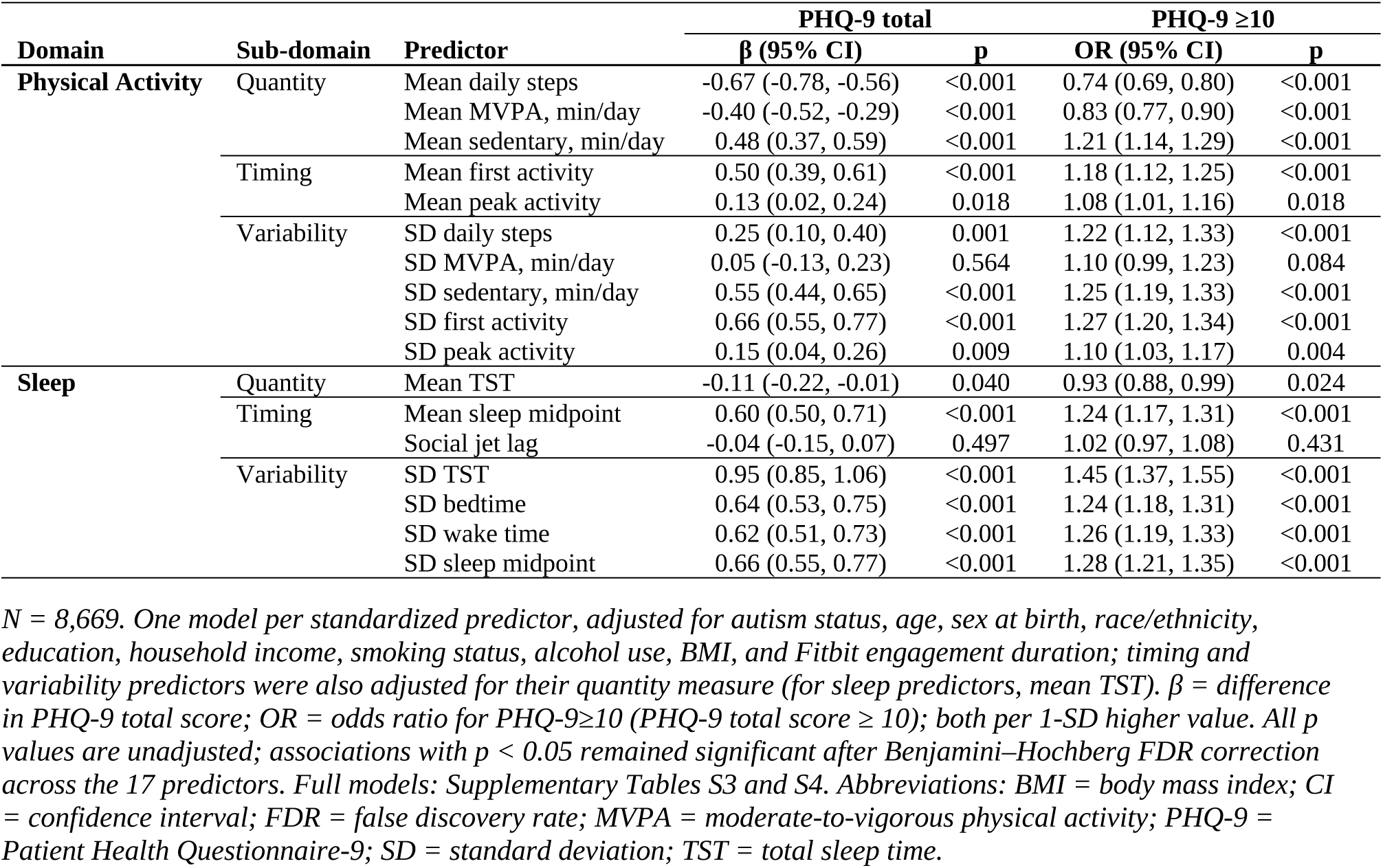
Associations of Wearable-Derived Predictors With Depressive Symptoms.

Later PA timing was associated with higher depression scores and odds of depression, independent of their respective quantity metric (Table 2). For example, a 1 SD later first activity time was associated with a 0.50-point higher score (β = 0.50; 95% CI: 0.39, 0.61) and 18% increased odds of depression (OR = 1.18; 95% CI: 1.12, 1.25).

Increased day-to-day variability in steps, sedentary time, and PA timing was associated with higher depression scores and odds of depression, independent of their respective quantity metric, whereas variability in MVPA was not (Table 2). A 1 SD increase in the variability in steps per day was associated with a 0.25-point higher score (β = 0.25; 95% CI: 0.10, 0.40) and 22% increased odds of depression (OR = 1.22; 95% CI: 1.12, 1.33).

### Sleep Associations With Depressive Symptoms

A 1 SD increase in TST was associated with a 0.11-point lower PHQ-9 score (β = −0.11; 95% CI: −0.22, −0.01) and 7% reduced odds of depression (OR = 0.93; 95% CI: 0.88, 0.99) (Table 2). Independent of TST, later sleep timing was associated with higher depression scores and odds of depression. For example, a 1 SD later sleep midpoint was associated with a 0.60-point higher score (β = 0.60; 95% CI: 0.50, 0.71) and 24% increased odds of depression (OR = 1.24; 95% CI: 1.17, 1.31).

Increased variability in sleep patterns was associated with depressive symptoms, independent of TST (Table 2). A 1 SD increase in the variability of TST was associated with a 0.95-point higher score (β = 0.95; 95% CI: 0.85, 1.06) and 45% higher odds of depression (OR = 1.45; 95% CI: 1.37, 1.55). Social jet lag was not associated with either depression outcome (Table 2).

### Ranking and Selection of Non-Redundant Predictors

Figure 1 ranks all individual modeled associations. Variability in TST had the strongest positive association and daily steps the strongest inverse association. The weakest positive association was for peak activity time (β = 0.13; 95% CI: 0.02, 0.24) and the weakest inverse association was for TST (β = −0.11; 95% CI: −0.22, −0.01); variability in MVPA and social jet lag were not associated with either outcome.

**Figure 1.**
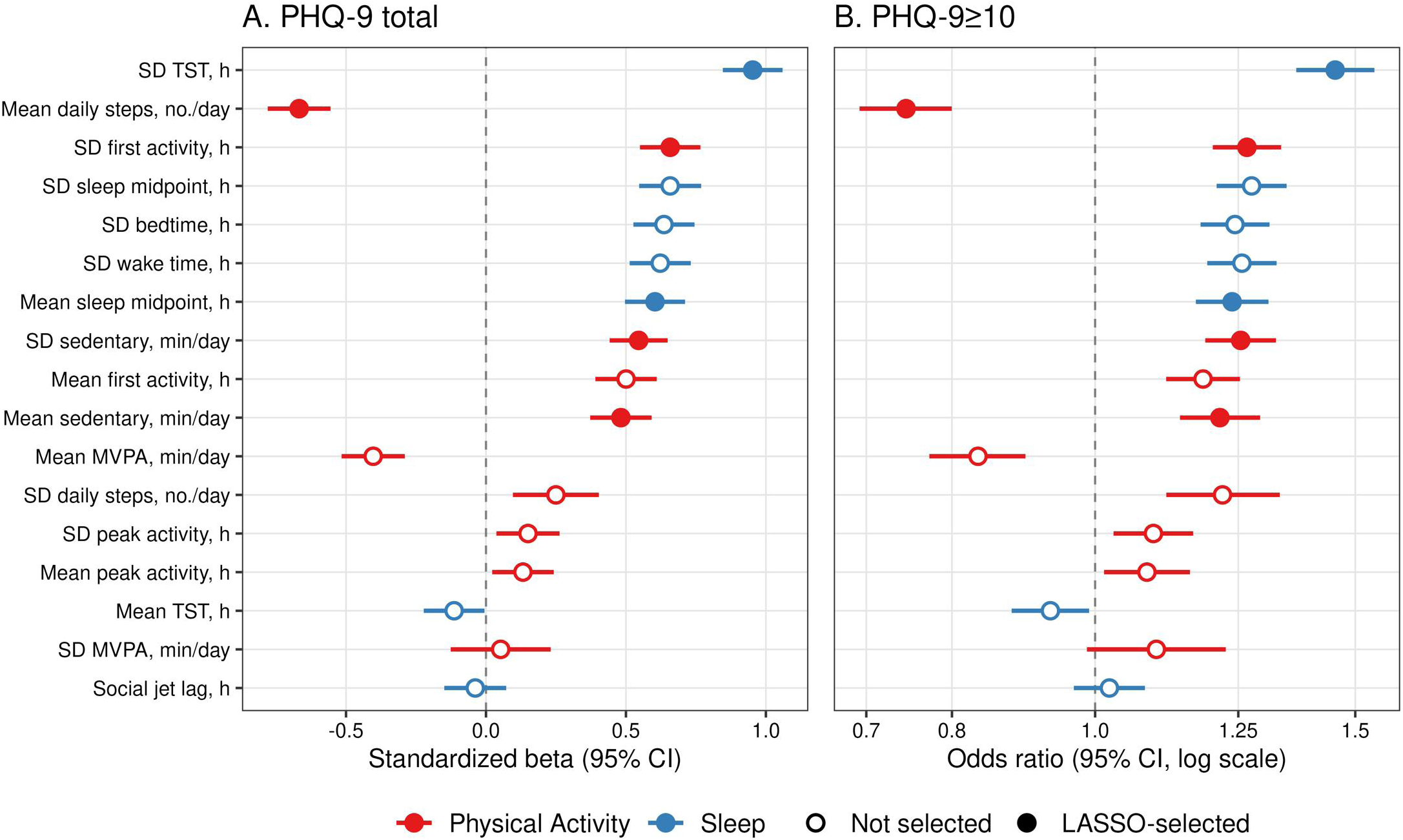
Standardized Effect Sizes for 17 Wearable-Derived Predictors. (A) β for PHQ-9 total score and (B) odds ratio for PHQ-9≥10 (log scale) with 95% CI, per 1-SD higher predictor value, from the models in Table 2, ordered by |β|. Red = physical activity; blue = sleep; filled points = predictors selected by LASSO (Supplementary Table S5). N = 8,669. Abbreviations as in Tables 2 and 3.

**Table 3.** LASSO-Selected Predictors: Autism-Stratified Estimates and Interaction Tests.

|  |  | **PHQ-9 total** |  |  | **PHQ-9 ≥10** |  |  |
|  |  | **Non-autistic** | **Autistic** |  | **Non-autistic** | **Autistic** |  |
|  |  | **N=8,504** | **N=165** |  | **N=8,504** | **N=165** |  |
| **Rank** | **Predictor** | **β (95% CI)** | **β (95% CI)** | **P-int** | **OR (95% CI)** | **OR (95% CI)** | **P-int** |
|---|---|---|---|---|---|---|---|
| 1 | SD TST | 0.95 (0.85, 1.06) | 0.94 (0.03, 1.84) | 0.854 | 1.46 (1.37, 1.55) | 1.44 (0.90, 2.34) | 0.651 |
| 2 | Mean daily steps | -0.67 (-0.78, -0.56) | -0.21 (-1.27, 0.85) | 0.619 | 0.74 (0.69, 0.80) | 0.75 (0.38, 1.39) | 0.651 |
| 3 | SD first activity | 0.66 (0.55, 0.77) | 0.44 (-0.62, 1.50) | 0.841 | 1.27 (1.20, 1.34) | 1.38 (0.77, 2.63) | 0.696 |
| 4 | Mean sleep midpoint | 0.61 (0.50, 0.71) | 0.26 (-0.61, 1.13) | 0.854 | 1.23 (1.16, 1.30) | 1.60 (0.98, 2.66) | 0.651 |
| 5 | SD sedentary, min/day | 0.54 (0.44, 0.65) | 1.10 (0.27, 1.93) | 0.841 | 1.25 (1.19, 1.32) | 1.66 (1.04, 2.76) | 0.775 |
| 6 | Mean sedentary, min/day | 0.49 (0.38, 0.60) | 0.29 (-0.59, 1.17) | 0.619 | 1.21 (1.14, 1.29) | 1.30 (0.77, 2.26) | 0.651 |

*N = 8,669 (8,504 non-autistic and 165 autistic adults). The six predictors were selected by least absolute shrinkage and selection operator (LASSO) regression (non-zero in at least 5 of 10 cross-validation folds in at least half of 50 repeated splits) and are ranked by the absolute size of their association with PHQ-9 total score in the full sample. Estimates are from models fit separately in non-autistic and autistic adults, adjusted for age, sex at birth, race/ethnicity, education, household income, smoking status, alcohol use, body mass index, and Fitbit engagement duration; timing and variability predictors were also adjusted for their quantity measure (for sleep predictors, mean total sleep time). β = difference in PHQ-9 total score per 1 SD of the predictor; OR = odds ratio for PHQ-9 ≥ 10 per 1 SD. P-int = p-value for the predictor × autism interaction term, false discovery rate (FDR)-corrected across the six predictors. CI = confidence interval; PHQ-9 = Patient Health Questionnaire-9; SD = standard deviation.*

We correlated all metrics (Supplementary Figure S1) and found several high correlation clusters (e.g., variability in bedtime, variability in wake time, and variability in sleep midpoint had r > 0.80, and mean first activity time and sleep midpoint had r = 0.93). In the cross-validated LASSO analysis (N = 8,669) six non-redundant predictors were selected. Daily steps, variability in TST, variability in first activity, and sleep midpoint were selected (non-zero in at least 5 of 10 folds) in all 50 splits, variability in sedentary time was selected in 80% of splits, and sedentary time was selected in 64% of splits. The remaining 11 predictors were not selected in any split (Figure 1 and Supplementary Table S5). The mean held-out AUC was 0.76.

### Moderation by Autism Status

Using only the LASSO-selected predictors, there were no predictor × autism interactions detected for either PHQ-9 total score or depression, before or after FDR correction (all unadjusted p ≥ 0.19; Table 3). Point estimates in autistic adults were in the same direction as in non-autistic adults for all six LASSO-selected predictors and both outcomes, but the 95% CIs were wider. For example, variability in TST had a similar association with PHQ-9 total score in autistic (β = 0.94; 95% CI: 0.03, 1.84) and non-autistic adults (β = 0.95; 95% CI: 0.85, 1.06).

### Sensitivity Analysis: Predictor Selection Allowing for Non-Linear Associations

We repeated the predictor selection process using GAMSEL, which allowed for non-linear predictors to potentially be selected. The GAMSEL method selected five predictors, all as linear terms, and no non-linear effects were selected (Supplementary Table S6). All five were among the six LASSO-selected predictors (all except sedentary time). The mean held-out AUC was the same as with LASSO (0.76).

## DISCUSSION

We examined 17 Fitbit-derived measures of PA and sleep quantity, timing, and variability in autistic and non-autistic adults. Three key findings were observed. First, 15 of 17 measures were associated with depressive symptoms in the expected directions, with the strongest associations for variability in TST (higher symptoms) and daily steps (lower symptoms). Second, LASSO retained six measures as carrying non-redundant information, in the following order of association strength: variability in TST, daily steps, variability in first activity, sleep midpoint, variability in sedentary time, and sedentary time. Third, associations did not differ by autism status for either depression outcome, although the autism-specific estimates were less precise.

The main associations align with prior evidence linking physical inactivity (Schuch et al., 2018) and short sleep (Zhai et al., 2015) to depression in adults, and the timing associations agree with UK Biobank findings that earlier activity timing and a morning chronotype are associated with a lower risk of depression (Tian et al., 2025; Wang et al., 2026). Most timing and variability associations were independent of the corresponding quantity measure. This mirrors the Sleep Regularity Index findings of Li et al. (2025), which were independent of meeting sleep duration guidelines. Thus, the timing and regularity of PA and sleep relate to depressive symptoms beyond how much people move or sleep. Social jet lag and variability in MVPA were the only measures not associated with depressive symptoms, possibly because social jet lag was small in this mostly middle-aged and older sample (mean 28 minutes) and variability in MVPA was highly correlated with mean MVPA (r = 0.80), which was included in the same model.

We modeled all associations as linear, and GAMSEL retained no measure as a non-linear term. However, meta-analytic evidence links both short and long sleep to depression (Zhai et al., 2015), and an AoU study found a J-shaped association between Fitbit-measured sleep duration and incident major depressive disorder (Zheng et al., 2024). Because 64% of our participants averaged less than 7 hours, our TST estimate mainly reflects shorter sleep, and future studies should test non-linear and threshold associations, especially for sleep duration.

It would not be practical to consider all 15 associated measures as independent intervention targets, so we leveraged LASSO regression as a data-driven approach to identify the most relevant measures. The six metrics retained reflect how much people move and sit (daily steps and sedentary time), when they sleep (sleep midpoint), and the regularity of their sleep, activity, and sedentary patterns (variability in TST, first activity, and sedentary time).

Step count per day was the second-ranked retained metric. A recent meta-analysis reported a lower risk of depression with each additional 1,000 daily steps (Bizzozero-Peroni et al., 2024). Steps accumulate across light and moderate-to-vigorous intensities and so reflect overall PA volume. Steps and MVPA were strongly correlated (r = 0.78), so LASSO may have kept steps because it carried most of the information the two measures share. Sedentary time, only moderately correlated with steps (r = −0.56), was also retained, consistent with dose–response evidence that sedentary behavior and PA are independently associated with depression risk (Wang et al., 2025). Sleep midpoint was the only timing measure retained. It was highly correlated with first activity time (r = 0.93), so the two largely capture the same later daily schedule, and LASSO kept only one of them. Its retention suggests that a later daily schedule carries information about depressive symptoms beyond PA volume and sleep regularity.

Variability in TST was selected and ranked first in strength of association with depression symptoms. This agrees with a systematic review and cohort studies, including one in AoU, linking sleep irregularity to depression (Bei et al., 2016; Fang et al., 2021; Li et al., 2025; Zheng et al., 2024). TST variability was associated with symptoms independent of mean TST and was retained by LASSO when mean TST was not, suggesting that night-to-night consistency of sleep carried more information about depressive symptoms than average sleep duration in this sample. Irregular sleep partly reflects intermittent short and long sleep, so regularity and duration overlap but are not interchangeable (Chaput et al., 2026). Variability in first activity time and in sedentary time was also retained. Together with variability in TST, these measures may reflect how stable daily routines are; social zeitgeber theory proposes that disrupted routines destabilize circadian rhythms and can trigger depressive episodes in vulnerable people (Grandin et al., 2006).

We found no statistical evidence that associations of the retained measures differed by autism status. This is consistent with reviews suggesting that risk factors for depression largely overlap between autistic people and the general population (Oakley, Loth, & Murphy, 2021). Therefore, the six retained measures could be prioritized as targets for intervention studies that test whether changing them prevents or reduces depressive symptoms, including for autistic adults. Current PA guidelines recommend limiting sedentary time as well as meeting MVPA targets (Bull et al., 2020; Piercy et al., 2018), and daily steps are a simple, scalable way to track overall activity. Sleep timing is one dimension of the sleep health framework (Buysse, 2014), sleep regularity has been proposed as a modifiable target that wearables can track (Kalkanis et al., 2025), and sleep interventions for autistic adults have been called an urgent health priority (Richdale & Morris, 2026).

We had expected weaker associations in autistic adults because their regular routines may partly reflect insistence on sameness, a core autistic trait (Spackman et al., 2023), rather than a stable circadian rhythm, in which case regularity would be a weaker marker of depression risk. Instead, none of the interactions, including those for the three regularity measures, was significant even before correction, and variability in TST had a similar association with PHQ-9 total score in both groups. A non-significant interaction does not establish equivalence. Larger autistic samples are needed to determine whether the selected sleep and PA variables operate in the same way in autistic adults.

### Strengths and Limitations

To our knowledge, this is the first study to test whether wearable-derived PA and sleep markers, spanning quantity, timing, and regularity, are associated differently with depression in autistic and non-autistic adults. We used a large sample with long-term Fitbit monitoring (mean 831 nights) and standardized PHQ-9 assessments, and the autistic subgroup consisted mostly of middle-aged and older adults, an age group that has accounted for less than 1% of published autism research (Mason et al., 2022). Long monitoring periods are important for the variability measures, because reliable estimates of night-to-night variability may require 41 to 65 nights, far more than the roughly 7 days of accelerometry typical of large cohorts (Chaput et al., 2026). We also adjusted timing and variability associations for overall quantity, reduced 17 correlated metrics to a non-redundant subset with cross-validated penalized regression, and controlled the false discovery rate throughout.

This study also has limitations. First, the cross-sectional design precludes causal inference, and the PHQ-9 was assessed once, in 2020, whereas wearable data were captured over multiple years, typically spanning 2019 to 2023; about half of participants had wearable data both before and after their depression data were collected. Second, we used EHR ICD-10 and ICD-9 codes to define autism and could not verify if participants had received a formal diagnosis; this misclassification would likely bias group differences toward the null. Third, requiring sufficient Fitbit data may have selected autistic adults who tolerate wrist-worn devices; in one study, 23.4% of autistic youth with high behavioral acuity did not accept a wrist-worn biosensor (Taylor et al., 2026), and sensory sensitivity and wearable acceptability were not measured in AoU. Fitbit contributors also differ from the wider AoU population (Bailey et al., 2025), and our sample was predominantly non-Hispanic White, female, highly educated, and middle-aged or older, so the findings may not generalize to adults from underrepresented racial and ethnic groups, to younger autistic adults, or to the U.S. population. Fourth, although the PHQ-9 has shown good convergent validity in autistic adults, its factor structure differed from that in non-autistic adults (Arnold et al., 2020), and it has not been validated against a diagnostic interview in this population, so it may not capture autism-specific presentations of depression. Fifth, the autistic subgroup was small, so autism-specific estimates were imprecise; predictors were selected in a sample that was 98% non-autistic, so measures that matter specifically for autistic adults may have been missed, and sex differences could not be examined. Sixth, residual confounding is possible.

## Conclusion

In a large cohort with long-term wearable monitoring, lower daily step counts, more sedentary time, shorter and more variable sleep, and later and less regular sleep and physical activity timing were associated with more depressive symptoms in a pooled sample of autistic and non-autistic adults. A data-driven approach identified six measures (daily steps, sedentary time and its variability, sleep midpoint, and the variability of TST and first activity time) that carried non-redundant information about depression. Finally, with no evidence that their associations differed for autistic adults, these six measures are candidate targets for intervention studies of depression that include autistic adults.

## Data Availability

This study used data from the All of Us Research Program's Controlled Tier Dataset v8 (C2024Q3R8), available to authorized users on the Researcher Workbench (https://workbench.researchallofus.org/). Data access requires registration and approval through the All of Us Research Program. All aggregate results produced in the present study are contained in the manuscript and supplementary material, and the analysis code is available upon reasonable request to the authors.

## Acknowledgments

We gratefully acknowledge All of Us participants for their contributions, without whom this research would not have been possible. We also thank the National Institutes of Health’s All of Us Research Program for making available the participant data examined in this study. The All of Us Research Program is supported by the National Institutes of Health, Office of the Director: Regional Medical Centers: 1 OT2 OD026549; 1 OT2 OD026554; 1 OT2 OD026557; 1 OT2 OD026556; 1 OT2 OD026550; 1 OT2 OD 026552; 1 OT2 OD026553; 1 OT2 OD026548; 1 OT2 OD026551; 1 OT2 OD026555; IAA #: AOD 16037; Federally Qualified Health Centers: HHSN 263201600085U; Data and Research Center: 5 U2C OD023196; Biobank: 1 U24 OD023121; The Participant Center: U24 OD023176; Participant Technology Systems Center: 1 U24 OD023163; Communications and Engagement: 3 OT2 OD023205; 3 OT2 OD023206; and Community Partners: 1 OT2 OD025277; 3 OT2 OD025315; 1 OT2 OD025337; 1 OT2 OD025276. In addition, the All of Us Research Program would not be possible without the leadership and dedication of the All of Us Research Program Participants Advisory Boards.

## Statements and Declarations

### Ethical considerations

The All of Us Research Program protocol was approved by the All of Us Institutional Review Board, and the program follows the U.S. Federal Policy for the Protection of Human Subjects. This secondary analysis used only de-identified data accessed through the All of Us Researcher Workbench under the program’s Data Use and Registration Agreement; no additional institutional review board approval was required.

### Consent to participate

All participants provided electronic informed consent at enrollment in the All of Us Research Program.

### Consent for publication

Not applicable.

