## Supplementary Material for "Quantity, Timing, and Variability in Physical Activity and Sleep as Predictors of Depression in the Context of Autistic and Non-Autistic Adults"

#### Supplementary Table of Contents


Supplementary Table S1. Wearable Data Processing Procedures

Supplementary Table S2. Variable Definitions and All of Us Data Source Reference

Supplementary Table S3. Full Model Coefficients (Linear Regression, PHQ-9 Total Score)

Supplementary Table S4. Full Model Coefficients (Logistic Regression, Depression Caseness)

Supplementary Figure S1. Correlations Among the 17 Wearable-Derived Predictors

Supplementary Table S5. LASSO Variable Selection Frequency Across 17 Wearable-Derived Predictors

Supplementary Table S6. Generalized Additive Model Selection (GAMSEL) of the 17 Wearable-Derived Predictors

### Supplementary Table S1. Wearable Data Processing Procedures

| Aspect | Detail |
| --- | --- |
| WEAR enrollment among autistic participants | Fewer than 20 of the autistic participants in the final analytic sample were enrolled through the WEAR program (exact count not reported, in accordance with the All of Us Data and Statistics Dissemination Policy). |
| CDR version and data coverage | Controlled Tier v8 (dataset C2024Q3R8, released February 2025) was the first AoU Fitbit data release to include WEAR program participants and contains Fitbit data through October 1, 2023. |
| Day-level exclusions | Days were excluded if (1) sleep summaries had zero simultaneous heart rate; (2) the sum of all physical activity and time-in-bed estimates exceeded 1,440 minutes; (3) sedentary minutes were ≥1,440; (4) lightly active minutes were ≥1,440; or (5) total steps were ≥100,000 (Bailey et al., 2025). |
| Night-level exclusions | Nights with total sleep time <180 minutes were excluded, because Fitbit requires ≥3 hours of PPG-based heart rate data for valid sleep period detection (Bailey et al., 2025). |
| Valid days and nights | A valid day required ≥20 hours of heart rate data (wear time), the strictest of the three validated thresholds proposed by Bailey et al. (2025), and passed the day-level exclusions above. Physical activity metrics were computed over valid days. Sleep metrics were computed over main sleep periods with total sleep time ≥180 minutes. Bedtime and wake time were the start and end of the last continuous run of each night's main sleep record, with gaps >60 minutes treated as separate segments. |
| Minimum days and nights | Physical activity metrics required ≥30 valid days, and first activity time and peak activity time each required ≥30 valid days with a value. Sleep metrics required ≥30 qualifying nights on valid days. Because social jet lag was included, participants were also required to have ≥8 weekday and ≥4 weekend nights, so that weekday and weekend sleep midpoints were each estimated from multiple nights. |
| Weekday and weekend nights | Each night was assigned to the calendar date 12 hours before sleep onset, so that a night belonged to the evening on which it began whether sleep started before or after midnight (e.g., sleep starting at 11:00 PM Friday or at 1:00 AM Saturday counted as Friday night). Friday and Saturday nights were weekend nights; all other nights were weekday nights. |
| Sleep midpoint | Bedtime was expressed as hours from midnight, with clock times after 12:00 shifted by −24 hours, and the sleep midpoint was the average of bedtime and wake time. For the main sleep periods that began between 12:00 and 18:00 (about 0.5% of nights), this places the midpoint 12 hours from its clock time; these nights were retained. |
| First and peak activity time | Wake time was the end of the last continuous segment (gaps >60 minutes split segments) of a main sleep period with total sleep time ≥180 minutes; when two such periods ended on the same calendar day, the earlier wake time was used. First activity time was the clock time of the first minute with steps >0 at or after that day's wake time. Peak activity time was the start of the clock hour with the most steps, with ties assigned to the earlier hour; days without steps had no peak activity time. |

*AoU = All of Us; CDR = Curated Data Repository; PPG = photoplethysmography; TST = total sleep time.*

### Supplementary Table S2. Variable Definitions and All of Us Data Source Reference

| Variable | AoU Table | Column(s) |
| --- | --- | --- |
| Daily steps (mean, SD) | activity_summary | steps |
| MVPA (mean, SD) | activity_summary | fairly_active_minutes, very_active_minutes |
| Sedentary time (mean, SD) | activity_summary | sedentary_minutes |
| First activity time, peak activity time (mean, SD) | steps_intraday, sleep_level | steps, datetime; start_datetime, duration_in_min (wake time) |
| Bedtime, wake time, sleep midpoint (mean, SD) | sleep_level | start_datetime, duration_in_min |
| Total sleep time (TST; mean, SD) | sleep_daily_summary | minute_asleep |
| Social jet lag | sleep_level, sleep_daily_summary | (derived from bedtime/wake time; see Supplementary Table S1) |
| PHQ-9 total score | ds_survey | question, answer (PHQ-9 items) |
| Autism status | condition_occurrence | condition_concept_id, condition_source_value |
| Fitbit engagement duration | sleep_daily_summary | sleep_date (count of distinct dates) |
| Sex at birth, race/ethnicity | person | sex_at_birth_concept_id, race_concept_id, ethnicity_concept_id |
| Education, household income | ds_survey (Basics) | question, answer |
| Smoking status | ds_survey (Lifestyle) | question, answer ('Smoking: 100 Cigs Lifetime'; 'Smoking: Smoke Frequency') |
| Alcohol use, past year | ds_survey (Lifestyle) | question, answer ('Alcohol: Alcohol Participant'; 'Alcohol: Drink Frequency Past Year') |
| Body mass index (BMI) | measurement | measurement_concept_id 3038553, value_as_number |

*All of Us Controlled Tier dataset v8 (C2024Q3R8). Autism status: any diagnosis of ICD-10 F84.0, F84.1, F84.5, F84.8, or F84.9 (or descendant concepts) or ICD-9 299. Survey items used the most recent answer; skipped, "prefer not to answer," and "don't know" answers were treated as missing. Smoking: never (<100 lifetime cigarettes), former, or current. BMI: median recorded value (12–80 $kg/m^2$). AoU = All of Us; BMI = body mass index; MVPA = moderate-to-vigorous physical activity; PHQ-9 = Patient Health Questionnaire-9; SD = standard deviation; TST = total sleep time.*

### Supplementary Table S3. Full Model Coefficients (Linear Regression, PHQ-9 Total Score)

| Predictor | Term | β (95% CI) | p |
|---|---|---|---|
| *Mean daily steps* | Intercept | 9.82 (9.05, 10.60) | **<0.001** |
| | Mean daily steps (main predictor) | -0.67 (-0.78, -0.56) | **<0.001** |
| | *Autism status (ref: non-autistic)* | | |
| | Autistic | 0.95 (0.21, 1.70) | **0.012** |
| | Age, years | -0.11 (-0.12, -0.11) | **<0.001** |
| | *Sex at birth (ref: female)* | | |
| | Male | -0.70 (-0.93, -0.47) | **<0.001** |
| | *Race/ethnicity (ref: non-Hispanic White)* | | |
| | Hispanic or Latino | -0.10 (-0.50, 0.30) | 0.628 |
| | Non-Hispanic Black or African American | -1.51 (-1.99, -1.02) | **<0.001** |
| | Non-Hispanic Asian | -0.64 (-1.21, -0.08) | **0.026** |
| | Non-Hispanic, more than one population | -0.42 (-0.94, 0.10) | 0.112 |
| | Another race/ethnicity | 0.50 (-0.39, 1.39) | 0.270 |
| | *Education (ref: college graduate)* | | |
| | High school or less | 0.44 (-0.03, 0.91) | 0.064 |
| | Some college | 0.36 (0.07, 0.65) | **0.014** |
| | Advanced degree | 0.05 (-0.20, 0.29) | 0.721 |
| | *Household income (ref: $75,000–$149,999)* | | |
| | <$35,000 | 1.82 (1.49, 2.14) | **<0.001** |
| | $35,000–$74,999 | 0.44 (0.18, 0.71) | **0.001** |
| | ≥$150,000 | -0.14 (-0.43, 0.15) | 0.357 |
| | *Smoking status (ref: never)* | | |
| | Former | 0.63 (0.39, 0.86) | **<0.001** |
| | Current | 1.74 (1.25, 2.24) | **<0.001** |
| | *Alcohol use, past year (ref: none)* | | |
| | Monthly or less | 0.00 (-0.32, 0.32) | 0.993 |
| | 2–4 times/month | -0.25 (-0.59, 0.10) | 0.158 |
| | ≥2 times/week | -0.22 (-0.55, 0.11) | 0.185 |
| | BMI, $kg/m^2$ | 0.07 (0.05, 0.09) | **<0.001** |
| | *Engagement duration (ref: short-term)* | | |
| | Mid-term | -0.34 (-0.72, 0.05) | 0.086 |
| | Long-term | -0.15 (-0.39, 0.08) | 0.201 |
| *Mean MVPA, min/day* | Intercept | 9.02 (8.26, 9.78) | **<0.001** |
| | Mean MVPA, min/day (main predictor) | -0.40 (-0.52, -0.29) | **<0.001** |
| | *Autism status (ref: non-autistic)* | | |
| | Autistic | 1.03 (0.28, 1.78) | **0.007** |
| | Age, years | -0.11 (-0.12, -0.10) | **<0.001** |
| | *Sex at birth (ref: female)* | | |
| | Male | -0.64 (-0.88, -0.40) | **<0.001** |
| | *Race/ethnicity (ref: non-Hispanic White)* | | |

| Predictor | Term | β (95% CI) | p |
|---|---|---|---|
| | Hispanic or Latino | -0.16 (-0.56, 0.24) | 0.442 |
| | Non-Hispanic Black or African American | -1.57 (-2.06, -1.08) | **<0.001** |
| | Non-Hispanic Asian | -0.63 (-1.20, -0.07) | **0.029** |
| | Non-Hispanic, more than one population | -0.40 (-0.92, 0.12) | 0.129 |
| | Another race/ethnicity | 0.47 (-0.42, 1.37) | 0.302 |
| | *Education (ref: college graduate)* | | |
| | High school or less | 0.40 (-0.07, 0.87) | 0.096 |
| | Some college | 0.37 (0.08, 0.66) | **0.012** |
| | Advanced degree | 0.06 (-0.19, 0.31) | 0.631 |
| | *Household income (ref: $75,000–$149,999)* | | |
| | <$35,000 | 1.93 (1.61, 2.25) | **<0.001** |
| | $35,000–$74,999 | 0.49 (0.22, 0.76) | **<0.001** |
| | ≥$150,000 | -0.16 (-0.45, 0.13) | 0.273 |
| | *Smoking status (ref: never)* | | |
| | Former | 0.64 (0.41, 0.88) | **<0.001** |
| | Current | 1.80 (1.30, 2.30) | **<0.001** |
| | *Alcohol use, past year (ref: none)* | | |
| | Monthly or less | -0.01 (-0.34, 0.31) | 0.927 |
| | 2–4 times/month | -0.28 (-0.63, 0.06) | 0.107 |
| | ≥2 times/week | -0.28 (-0.60, 0.05) | 0.098 |
| | BMI, $kg/m^2$ | 0.09 (0.07, 0.10) | **<0.001** |
| | *Engagement duration (ref: short-term)* | | |
| | Mid-term | -0.41 (-0.79, -0.02) | **0.038** |
| | Long-term | -0.24 (-0.48, 0.00) | **0.048** |
| *Mean sedentary, min/day* | Intercept | 9.67 (8.89, 10.45) | **<0.001** |
| | Mean sedentary, min/day (main predictor) | 0.48 (0.37, 0.59) | **<0.001** |
| | *Autism status (ref: non-autistic)* | | |
| | Autistic | 1.02 (0.27, 1.76) | **0.008** |
| | Age, years | -0.11 (-0.12, -0.11) | **<0.001** |
| | *Sex at birth (ref: female)* | | |
| | Male | -0.95 (-1.18, -0.72) | **<0.001** |
| | *Race/ethnicity (ref: non-Hispanic White)* | | |
| | Hispanic or Latino | -0.17 (-0.57, 0.23) | 0.409 |
| | Non-Hispanic Black or African American | -1.70 (-2.19, -1.21) | **<0.001** |
| | Non-Hispanic Asian | -0.80 (-1.37, -0.23) | **0.006** |
| | Non-Hispanic, more than one population | -0.46 (-0.98, 0.05) | 0.079 |
| | Another race/ethnicity | 0.40 (-0.49, 1.30) | 0.379 |
| | *Education (ref: college graduate)* | | |
| | High school or less | 0.54 (0.06, 1.01) | **0.026** |
| | Some college | 0.42 (0.12, 0.71) | **0.005** |
| | Advanced degree | 0.02 (-0.23, 0.27) | 0.855 |
| | *Household income (ref: $75,000–$149,999)* | | |

| Predictor | Term | β (95% CI) | p |
|---|---|---|---|
| | <$35,000 | 1.88 (1.56, 2.20) | **<0.001** |
| | $35,000–$74,999 | 0.47 (0.20, 0.73) | **<0.001** |
| | ≥$150,000 | -0.21 (-0.50, 0.08) | 0.163 |
| | *Smoking status (ref: never)* | | |
| | Former | 0.67 (0.43, 0.90) | **<0.001** |
| | Current | 1.81 (1.31, 2.31) | **<0.001** |
| | *Alcohol use, past year (ref: none)* | | |
| | Monthly or less | 0.00 (-0.32, 0.32) | 0.981 |
| | 2–4 times/month | -0.27 (-0.61, 0.07) | 0.123 |
| | ≥2 times/week | -0.22 (-0.54, 0.11) | 0.195 |
| | BMI, $kg/m^2$ | 0.08 (0.06, 0.10) | **<0.001** |
| | *Engagement duration (ref: short-term)* | | |
| | Mid-term | -0.40 (-0.79, -0.02) | **0.039** |
| | Long-term | -0.24 (-0.48, 0.00) | **0.046** |
| *Mean first activity* | Intercept | 9.47 (8.70, 10.25) | **<0.001** |
| | Mean first activity (main predictor) | 0.50 (0.39, 0.61) | **<0.001** |
| | Quantity covariate: Mean daily steps | -0.53 (-0.64, -0.41) | **<0.001** |
| | *Autism status (ref: non-autistic)* | | |
| | Autistic | 1.00 (0.25, 1.74) | **0.008** |
| | Age, years | -0.11 (-0.11, -0.10) | **<0.001** |
| | *Sex at birth (ref: female)* | | |
| | Male | -0.71 (-0.94, -0.48) | **<0.001** |
| | *Race/ethnicity (ref: non-Hispanic White)* | | |
| | Hispanic or Latino | -0.11 (-0.51, 0.29) | 0.580 |
| | Non-Hispanic Black or African American | -1.54 (-2.03, -1.06) | **<0.001** |
| | Non-Hispanic Asian | -0.69 (-1.25, -0.12) | **0.017** |
| | Non-Hispanic, more than one population | -0.39 (-0.90, 0.12) | 0.136 |
| | Another race/ethnicity | 0.52 (-0.37, 1.41) | 0.250 |
| | *Education (ref: college graduate)* | | |
| | High school or less | 0.47 (0.00, 0.94) | **0.049** |
| | Some college | 0.33 (0.05, 0.62) | **0.023** |
| | Advanced degree | 0.05 (-0.20, 0.29) | 0.720 |
| | *Household income (ref: $75,000–$149,999)* | | |
| | <$35,000 | 1.68 (1.36, 2.00) | **<0.001** |
| | $35,000–$74,999 | 0.42 (0.16, 0.69) | **0.002** |
| | ≥$150,000 | -0.13 (-0.41, 0.16) | 0.392 |
| | *Smoking status (ref: never)* | | |
| | Former | 0.62 (0.39, 0.86) | **<0.001** |
| | Current | 1.76 (1.27, 2.26) | **<0.001** |
| | *Alcohol use, past year (ref: none)* | | |
| | Monthly or less | -0.01 (-0.33, 0.30) | 0.933 |
| | 2–4 times/month | -0.24 (-0.58, 0.10) | 0.163 |

| Predictor | Term | β (95% CI) | p |
| --- | --- | --- | --- |
| | ≥2 times/week | -0.23 (-0.55, 0.10) | 0.168 |
| | BMI, $kg/m^2$ | 0.07 (0.05, 0.09) | **<0.001** |
| | *Engagement duration (ref: short-term)* | | |
| | Mid-term | -0.31 (-0.69, 0.07) | 0.108 |
| | Long-term | -0.14 (-0.38, 0.09) | 0.234 |
| *Mean peak activity* | Intercept | 9.68 (8.90, 10.46) | **<0.001** |
| | Mean peak activity (main predictor) | 0.13 (0.02, 0.24) | **0.018** |
| | Quantity covariate: Mean daily steps | -0.63 (-0.75, -0.52) | **<0.001** |
| | *Autism status (ref: non-autistic)* | | |
| | Autistic | 0.95 (0.21, 1.70) | **0.012** |
| | Age, years | -0.11 (-0.12, -0.10) | **<0.001** |
| | *Sex at birth (ref: female)* | | |
| | Male | -0.71 (-0.95, -0.48) | **<0.001** |
| | *Race/ethnicity (ref: non-Hispanic White)* | | |
| | Hispanic or Latino | -0.11 (-0.51, 0.29) | 0.603 |
| | Non-Hispanic Black or African American | -1.52 (-2.01, -1.03) | **<0.001** |
| | Non-Hispanic Asian | -0.65 (-1.22, -0.09) | **0.024** |
| | Non-Hispanic, more than one population | -0.42 (-0.94, 0.09) | 0.107 |
| | Another race/ethnicity | 0.48 (-0.41, 1.38) | 0.287 |
| | *Education (ref: college graduate)* | | |
| | High school or less | 0.45 (-0.02, 0.92) | 0.059 |
| | Some college | 0.37 (0.08, 0.66) | **0.013** |
| | Advanced degree | 0.04 (-0.21, 0.29) | 0.751 |
| | *Household income (ref: $75,000–$149,999)* | | |
| | <$35,000 | 1.81 (1.49, 2.13) | **<0.001** |
| | $35,000–$74,999 | 0.45 (0.18, 0.71) | **0.001** |
| | ≥$150,000 | -0.13 (-0.42, 0.16) | 0.370 |
| | *Smoking status (ref: never)* | | |
| | Former | 0.63 (0.39, 0.87) | **<0.001** |
| | Current | 1.74 (1.24, 2.24) | **<0.001** |
| | *Alcohol use, past year (ref: none)* | | |
| | Monthly or less | -0.01 (-0.33, 0.31) | 0.962 |
| | 2–4 times/month | -0.26 (-0.60, 0.08) | 0.137 |
| | ≥2 times/week | -0.23 (-0.55, 0.10) | 0.173 |
| | BMI, $kg/m^2$ | 0.07 (0.05, 0.09) | **<0.001** |
| | *Engagement duration (ref: short-term)* | | |
| | Mid-term | -0.34 (-0.72, 0.04) | 0.083 |
| | Long-term | -0.16 (-0.40, 0.07) | 0.171 |
| *SD daily steps* | Intercept | 9.72 (8.95, 10.50) | **<0.001** |
| | SD daily steps (main predictor) | 0.25 (0.10, 0.40) | **0.001** |
| | Quantity covariate: Mean daily steps | -0.84 (-1.00, -0.69) | **<0.001** |
| | *Autism status (ref: non-autistic)* | | |

| Predictor | Term | β (95% CI) | p |
| --- | --- | --- | --- |
| | Autistic | 0.96 (0.21, 1.70) | **0.012** |
| | Age, years | -0.11 (-0.12, -0.10) | **<0.001** |
| | *Sex at birth (ref: female)* | | |
| | Male | -0.74 (-0.97, -0.51) | **<0.001** |
| | *Race/ethnicity (ref: non-Hispanic White)* | | |
| | Hispanic or Latino | -0.09 (-0.49, 0.31) | 0.646 |
| | Non-Hispanic Black or African American | -1.52 (-2.01, -1.03) | **<0.001** |
| | Non-Hispanic Asian | -0.67 (-1.24, -0.11) | **0.019** |
| | Non-Hispanic, more than one population | -0.43 (-0.95, 0.08) | 0.101 |
| | Another race/ethnicity | 0.48 (-0.41, 1.37) | 0.289 |
| | *Education (ref: college graduate)* | | |
| | High school or less | 0.45 (-0.02, 0.92) | 0.063 |
| | Some college | 0.36 (0.07, 0.65) | **0.015** |
| | Advanced degree | 0.04 (-0.21, 0.29) | 0.741 |
| | *Household income (ref: $75,000–$149,999)* | | |
| | <$35,000 | 1.79 (1.47, 2.12) | **<0.001** |
| | $35,000–$74,999 | 0.44 (0.17, 0.70) | **0.001** |
| | ≥$150,000 | -0.14 (-0.43, 0.15) | 0.338 |
| | *Smoking status (ref: never)* | | |
| | Former | 0.63 (0.39, 0.86) | **<0.001** |
| | Current | 1.75 (1.25, 2.25) | **<0.001** |
| | *Alcohol use, past year (ref: none)* | | |
| | Monthly or less | -0.01 (-0.33, 0.31) | 0.958 |
| | 2–4 times/month | -0.26 (-0.60, 0.08) | 0.134 |
| | ≥2 times/week | -0.23 (-0.56, 0.09) | 0.161 |
| | BMI, $kg/m^2$ | 0.07 (0.05, 0.09) | **<0.001** |
| | *Engagement duration (ref: short-term)* | | |
| | Mid-term | -0.37 (-0.76, 0.01) | 0.056 |
| | Long-term | -0.19 (-0.43, 0.04) | 0.108 |
| *SD MVPA, min/day* | Intercept | 9.03 (8.26, 9.79) | **<0.001** |
| | SD MVPA, min/day (main predictor) | 0.05 (-0.13, 0.23) | 0.564 |
| | Quantity covariate: Mean MVPA, min/day | -0.44 (-0.62, -0.26) | **<0.001** |
| | *Autism status (ref: non-autistic)* | | |
| | Autistic | 1.03 (0.28, 1.78) | **0.007** |
| | Age, years | -0.11 (-0.12, -0.10) | **<0.001** |
| | *Sex at birth (ref: female)* | | |
| | Male | -0.65 (-0.90, -0.40) | **<0.001** |
| | *Race/ethnicity (ref: non-Hispanic White)* | | |
| | Hispanic or Latino | -0.16 (-0.56, 0.24) | 0.433 |
| | Non-Hispanic Black or African American | -1.57 (-2.06, -1.08) | **<0.001** |
| | Non-Hispanic Asian | -0.64 (-1.20, -0.07) | **0.028** |
| | Non-Hispanic, more than one population | -0.41 (-0.93, 0.11) | 0.125 |

| Predictor | Term | β (95% CI) | p |
| --- | --- | --- | --- |
| | Another race/ethnicity | 0.48 (-0.42, 1.37) | 0.298 |
| | *Education (ref: college graduate)* | | |
| | High school or less | 0.40 (-0.08, 0.87) | 0.101 |
| | Some college | 0.37 (0.08, 0.66) | **0.013** |
| | Advanced degree | 0.06 (-0.19, 0.31) | 0.619 |
| | *Household income (ref: $75,000–$149,999)* | | |
| | <$35,000 | 1.93 (1.61, 2.25) | **<0.001** |
| | $35,000–$74,999 | 0.49 (0.22, 0.76) | **<0.001** |
| | ≥$150,000 | -0.16 (-0.45, 0.13) | 0.276 |
| | *Smoking status (ref: never)* | | |
| | Former | 0.64 (0.41, 0.88) | **<0.001** |
| | Current | 1.80 (1.30, 2.30) | **<0.001** |
| | *Alcohol use, past year (ref: none)* | | |
| | Monthly or less | -0.02 (-0.34, 0.30) | 0.913 |
| | 2–4 times/month | -0.29 (-0.63, 0.06) | 0.100 |
| | ≥2 times/week | -0.28 (-0.61, 0.05) | 0.094 |
| | BMI, $kg/m^2$ | 0.09 (0.07, 0.10) | **<0.001** |
| | *Engagement duration (ref: short-term)* | | |
| | Mid-term | -0.41 (-0.80, -0.03) | **0.036** |
| | Long-term | -0.24 (-0.48, -0.01) | **0.044** |
| *SD sedentary, min/day* | Intercept | 9.76 (8.99, 10.54) | **<0.001** |
| | SD sedentary, min/day (main predictor) | 0.55 (0.44, 0.65) | **<0.001** |
| | Quantity covariate: Mean sedentary, min/day | 0.51 (0.40, 0.62) | **<0.001** |
| | *Autism status (ref: non-autistic)* | | |
| | Autistic | 1.04 (0.30, 1.79) | **0.006** |
| | Age, years | -0.11 (-0.12, -0.10) | **<0.001** |
| | *Sex at birth (ref: female)* | | |
| | Male | -0.92 (-1.15, -0.69) | **<0.001** |
| | *Race/ethnicity (ref: non-Hispanic White)* | | |
| | Hispanic or Latino | -0.17 (-0.57, 0.23) | 0.408 |
| | Non-Hispanic Black or African American | -1.74 (-2.23, -1.25) | **<0.001** |
| | Non-Hispanic Asian | -0.80 (-1.37, -0.24) | **0.005** |
| | Non-Hispanic, more than one population | -0.42 (-0.93, 0.10) | 0.114 |
| | Another race/ethnicity | 0.40 (-0.49, 1.29) | 0.382 |
| | *Education (ref: college graduate)* | | |
| | High school or less | 0.42 (-0.05, 0.89) | 0.079 |
| | Some college | 0.36 (0.08, 0.65) | **0.013** |
| | Advanced degree | 0.05 (-0.20, 0.30) | 0.698 |
| | *Household income (ref: $75,000–$149,999)* | | |
| | <$35,000 | 1.83 (1.51, 2.15) | **<0.001** |
| | $35,000–$74,999 | 0.44 (0.17, 0.71) | **0.001** |
| | ≥$150,000 | -0.22 (-0.51, 0.07) | 0.133 |

| Predictor | Term | β (95% CI) | p |
|---|---|---|---|
| | *Smoking status (ref: never)* | | |
| | Former | 0.65 (0.42, 0.89) | **<0.001** |
| | Current | 1.73 (1.23, 2.22) | **<0.001** |
| | *Alcohol use, past year (ref: none)* | | |
| | Monthly or less | -0.04 (-0.36, 0.28) | 0.811 |
| | 2–4 times/month | -0.30 (-0.64, 0.04) | 0.088 |
| | ≥2 times/week | -0.22 (-0.55, 0.10) | 0.179 |
| | BMI, $kg/m^2$ | 0.07 (0.06, 0.09) | **<0.001** |
| | *Engagement duration (ref: short-term)* | | |
| | Mid-term | -0.60 (-0.98, -0.22) | **0.002** |
| | Long-term | -0.25 (-0.48, -0.01) | **0.039** |
| *SD first activity* | Intercept | 9.84 (9.07, 10.60) | **<0.001** |
| | SD first activity (main predictor) | 0.66 (0.55, 0.77) | **<0.001** |
| | Quantity covariate: Mean daily steps | -0.60 (-0.72, -0.49) | **<0.001** |
| | *Autism status (ref: non-autistic)* | | |
| | Autistic | 0.98 (0.24, 1.72) | **0.010** |
| | Age, years | -0.11 (-0.11, -0.10) | **<0.001** |
| | *Sex at birth (ref: female)* | | |
| | Male | -0.77 (-1.00, -0.54) | **<0.001** |
| | *Race/ethnicity (ref: non-Hispanic White)* | | |
| | Hispanic or Latino | -0.17 (-0.57, 0.23) | 0.401 |
| | Non-Hispanic Black or African American | -1.78 (-2.27, -1.29) | **<0.001** |
| | Non-Hispanic Asian | -0.70 (-1.27, -0.14) | **0.014** |
| | Non-Hispanic, more than one population | -0.48 (-1.00, 0.03) | 0.064 |
| | Another race/ethnicity | 0.40 (-0.48, 1.29) | 0.370 |
| | *Education (ref: college graduate)* | | |
| | High school or less | 0.37 (-0.09, 0.84) | 0.118 |
| | Some college | 0.24 (-0.04, 0.53) | 0.096 |
| | Advanced degree | 0.07 (-0.18, 0.32) | 0.582 |
| | *Household income (ref: $75,000–$149,999)* | | |
| | <$35,000 | 1.63 (1.31, 1.96) | **<0.001** |
| | $35,000–$74,999 | 0.38 (0.11, 0.64) | **0.005** |
| | ≥$150,000 | -0.15 (-0.43, 0.14) | 0.315 |
| | *Smoking status (ref: never)* | | |
| | Former | 0.60 (0.36, 0.83) | **<0.001** |
| | Current | 1.56 (1.06, 2.05) | **<0.001** |
| | *Alcohol use, past year (ref: none)* | | |
| | Monthly or less | 0.00 (-0.31, 0.32) | 0.978 |
| | 2–4 times/month | -0.17 (-0.51, 0.17) | 0.321 |
| | ≥2 times/week | -0.12 (-0.44, 0.21) | 0.479 |
| | BMI, $kg/m^2$ | 0.06 (0.04, 0.08) | **<0.001** |
| | *Engagement duration (ref: short-term)* | | |

| Predictor | Term | β (95% CI) | p |
| --- | --- | --- | --- |
| | Mid-term | -0.41 (-0.79, -0.03) | **0.033** |
| | Long-term | -0.25 (-0.48, -0.01) | **0.040** |
| *SD peak activity* | Intercept | 9.72 (8.94, 10.49) | **<0.001** |
| | SD peak activity (main predictor) | 0.15 (0.04, 0.26) | **0.009** |
| | Quantity covariate: Mean daily steps | -0.66 (-0.78, -0.55) | **<0.001** |
| | *Autism status (ref: non-autistic)* | | |
| | Autistic | 0.96 (0.21, 1.70) | **0.012** |
| | Age, years | -0.11 (-0.12, -0.10) | **<0.001** |
| | *Sex at birth (ref: female)* | | |
| | Male | -0.71 (-0.94, -0.48) | **<0.001** |
| | *Race/ethnicity (ref: non-Hispanic White)* | | |
| | Hispanic or Latino | -0.14 (-0.54, 0.26) | 0.503 |
| | Non-Hispanic Black or African American | -1.58 (-2.07, -1.09) | **<0.001** |
| | Non-Hispanic Asian | -0.68 (-1.25, -0.12) | **0.018** |
| | Non-Hispanic, more than one population | -0.45 (-0.96, 0.07) | 0.090 |
| | Another race/ethnicity | 0.48 (-0.42, 1.37) | 0.295 |
| | *Education (ref: college graduate)* | | |
| | High school or less | 0.46 (-0.01, 0.93) | 0.054 |
| | Some college | 0.36 (0.07, 0.65) | **0.014** |
| | Advanced degree | 0.04 (-0.21, 0.29) | 0.745 |
| | *Household income (ref: $75,000–$149,999)* | | |
| | <$35,000 | 1.81 (1.49, 2.13) | **<0.001** |
| | $35,000–$74,999 | 0.44 (0.17, 0.71) | **0.001** |
| | ≥$150,000 | -0.15 (-0.44, 0.14) | 0.301 |
| | *Smoking status (ref: never)* | | |
| | Former | 0.63 (0.39, 0.87) | **<0.001** |
| | Current | 1.73 (1.23, 2.22) | **<0.001** |
| | *Alcohol use, past year (ref: none)* | | |
| | Monthly or less | -0.01 (-0.33, 0.31) | 0.958 |
| | 2–4 times/month | -0.25 (-0.59, 0.09) | 0.155 |
| | ≥2 times/week | -0.20 (-0.53, 0.12) | 0.223 |
| | BMI, $kg/m^2$ | 0.07 (0.05, 0.08) | **<0.001** |
| | *Engagement duration (ref: short-term)* | | |
| | Mid-term | -0.34 (-0.73, 0.04) | 0.078 |
| | Long-term | -0.17 (-0.41, 0.07) | 0.158 |
| *Mean TST* | Intercept | 9.04 (8.27, 9.82) | **<0.001** |
| | Mean TST (main predictor) | -0.11 (-0.22, -0.01) | **0.040** |
| | *Autism status (ref: non-autistic)* | | |
| | Autistic | 1.02 (0.26, 1.77) | **0.008** |
| | Age, years | -0.11 (-0.12, -0.10) | **<0.001** |
| | *Sex at birth (ref: female)* | | |
| | Male | -0.95 (-1.19, -0.72) | **<0.001** |

| Predictor | Term | β (95% CI) | p |
| --- | --- | --- | --- |
| | *Race/ethnicity (ref: non-Hispanic White)* | | |
| | Hispanic or Latino | -0.21 (-0.61, 0.20) | 0.318 |
| | Non-Hispanic Black or African American | -1.68 (-2.18, -1.18) | **<0.001** |
| | Non-Hispanic Asian | -0.68 (-1.25, -0.10) | **0.020** |
| | Non-Hispanic, more than one population | -0.45 (-0.97, 0.07) | 0.091 |
| | Another race/ethnicity | 0.45 (-0.45, 1.35) | 0.323 |
| | *Education (ref: college graduate)* | | |
| | High school or less | 0.40 (-0.08, 0.87) | 0.101 |
| | Some college | 0.39 (0.10, 0.68) | **0.009** |
| | Advanced degree | 0.06 (-0.19, 0.31) | 0.664 |
| | *Household income (ref: $75,000–$149,999)* | | |
| | <$35,000 | 1.95 (1.63, 2.28) | **<0.001** |
| | $35,000–$74,999 | 0.51 (0.24, 0.78) | **<0.001** |
| | ≥$150,000 | -0.19 (-0.49, 0.10) | 0.194 |
| | *Smoking status (ref: never)* | | |
| | Former | 0.67 (0.43, 0.91) | **<0.001** |
| | Current | 1.84 (1.34, 2.34) | **<0.001** |
| | *Alcohol use, past year (ref: none)* | | |
| | Monthly or less | 0.00 (-0.32, 0.33) | 0.977 |
| | 2–4 times/month | -0.29 (-0.63, 0.06) | 0.101 |
| | ≥2 times/week | -0.28 (-0.61, 0.05) | 0.094 |
| | BMI, $kg/m^2$ | 0.10 (0.08, 0.11) | **<0.001** |
| | *Engagement duration (ref: short-term)* | | |
| | Mid-term | -0.47 (-0.86, -0.09) | **0.016** |
| | Long-term | -0.36 (-0.60, -0.13) | **0.003** |
| *Mean sleep midpoint* | Intercept | 8.95 (8.18, 9.72) | **<0.001** |
| | Mean sleep midpoint (main predictor) | 0.60 (0.50, 0.71) | **<0.001** |
| | Quantity covariate: Mean TST | -0.05 (-0.16, 0.06) | 0.391 |
| | *Autism status (ref: non-autistic)* | | |
| | Autistic | 1.06 (0.31, 1.80) | **0.005** |
| | Age, years | -0.10 (-0.11, -0.10) | **<0.001** |
| | *Sex at birth (ref: female)* | | |
| | Male | -0.95 (-1.18, -0.72) | **<0.001** |
| | *Race/ethnicity (ref: non-Hispanic White)* | | |
| | Hispanic or Latino | -0.23 (-0.63, 0.18) | 0.271 |
| | Non-Hispanic Black or African American | -1.74 (-2.23, -1.24) | **<0.001** |
| | Non-Hispanic Asian | -0.78 (-1.35, -0.22) | **0.007** |
| | Non-Hispanic, more than one population | -0.44 (-0.96, 0.08) | 0.096 |
| | Another race/ethnicity | 0.47 (-0.42, 1.37) | 0.299 |
| | *Education (ref: college graduate)* | | |
| | High school or less | 0.46 (-0.01, 0.93) | 0.056 |
| | Some college | 0.37 (0.08, 0.66) | **0.013** |

| Predictor | Term | β (95% CI) | p |
|---|---|---|---|
| | Advanced degree | 0.05 (-0.20, 0.30) | 0.676 |
| | *Household income (ref: $75,000–$149,999)* | | |
| | <$35,000 | 1.75 (1.43, 2.07) | **<0.001** |
| | $35,000–$74,999 | 0.46 (0.19, 0.72) | **<0.001** |
| | ≥$150,000 | -0.16 (-0.45, 0.13) | 0.284 |
| | *Smoking status (ref: never)* | | |
| | Former | 0.65 (0.41, 0.88) | **<0.001** |
| | Current | 1.81 (1.31, 2.31) | **<0.001** |
| | *Alcohol use, past year (ref: none)* | | |
| | Monthly or less | -0.01 (-0.33, 0.31) | 0.966 |
| | 2–4 times/month | -0.27 (-0.61, 0.07) | 0.120 |
| | ≥2 times/week | -0.25 (-0.58, 0.07) | 0.128 |
| | BMI, $kg/m^2$ | 0.09 (0.07, 0.10) | **<0.001** |
| | *Engagement duration (ref: short-term)* | | |
| | Mid-term | -0.42 (-0.80, -0.04) | **0.032** |
| | Long-term | -0.30 (-0.54, -0.07) | **0.011** |
| *Social jet lag* | Intercept | 9.08 (8.30, 9.86) | **<0.001** |
| | Social jet lag (main predictor) | -0.04 (-0.15, 0.07) | 0.497 |
| | Quantity covariate: Mean TST | -0.11 (-0.22, -0.01) | **0.039** |
| | *Autism status (ref: non-autistic)* | | |
| | Autistic | 1.02 (0.27, 1.77) | **0.008** |
| | Age, years | -0.11 (-0.12, -0.10) | **<0.001** |
| | *Sex at birth (ref: female)* | | |
| | Male | -0.95 (-1.19, -0.72) | **<0.001** |
| | *Race/ethnicity (ref: non-Hispanic White)* | | |
| | Hispanic or Latino | -0.20 (-0.61, 0.20) | 0.331 |
| | Non-Hispanic Black or African American | -1.67 (-2.17, -1.18) | **<0.001** |
| | Non-Hispanic Asian | -0.69 (-1.26, -0.11) | **0.019** |
| | Non-Hispanic, more than one population | -0.45 (-0.97, 0.07) | 0.090 |
| | Another race/ethnicity | 0.46 (-0.44, 1.36) | 0.320 |
| | *Education (ref: college graduate)* | | |
| | High school or less | 0.39 (-0.08, 0.87) | 0.102 |
| | Some college | 0.39 (0.10, 0.68) | **0.009** |
| | Advanced degree | 0.05 (-0.20, 0.31) | 0.668 |
| | *Household income (ref: $75,000–$149,999)* | | |
| | <$35,000 | 1.95 (1.62, 2.27) | **<0.001** |
| | $35,000–$74,999 | 0.51 (0.24, 0.78) | **<0.001** |
| | ≥$150,000 | -0.19 (-0.48, 0.10) | 0.198 |
| | *Smoking status (ref: never)* | | |
| | Former | 0.67 (0.43, 0.91) | **<0.001** |
| | Current | 1.84 (1.34, 2.34) | **<0.001** |
| | *Alcohol use, past year (ref: none)* | | |

| Predictor | Term | β (95% CI) | p |
| --- | --- | --- | --- |
| | Monthly or less | 0.01 (-0.32, 0.33) | 0.970 |
| | 2–4 times/month | -0.28 (-0.63, 0.06) | 0.105 |
| | ≥2 times/week | -0.28 (-0.61, 0.05) | 0.097 |
| | BMI, $kg/m^2$ | 0.10 (0.08, 0.11) | **<0.001** |
| | *Engagement duration (ref: short-term)* | | |
| | Mid-term | -0.47 (-0.85, -0.08) | **0.017** |
| | Long-term | -0.35 (-0.59, -0.12) | **0.003** |
| *SD TST* | Intercept | 9.64 (8.88, 10.41) | **<0.001** |
| | SD TST (main predictor) | 0.95 (0.85, 1.06) | **<0.001** |
| | Quantity covariate: Mean TST | -0.16 (-0.26, -0.05) | **0.004** |
| | *Autism status (ref: non-autistic)* | | |
| | Autistic | 1.00 (0.26, 1.74) | **0.008** |
| | Age, years | -0.11 (-0.11, -0.10) | **<0.001** |
| | *Sex at birth (ref: female)* | | |
| | Male | -0.87 (-1.10, -0.64) | **<0.001** |
| | *Race/ethnicity (ref: non-Hispanic White)* | | |
| | Hispanic or Latino | -0.23 (-0.63, 0.17) | 0.255 |
| | Non-Hispanic Black or African American | -1.91 (-2.40, -1.42) | **<0.001** |
| | Non-Hispanic Asian | -0.70 (-1.26, -0.14) | **0.015** |
| | Non-Hispanic, more than one population | -0.45 (-0.96, 0.06) | 0.085 |
| | Another race/ethnicity | 0.32 (-0.56, 1.21) | 0.472 |
| | *Education (ref: college graduate)* | | |
| | High school or less | 0.25 (-0.21, 0.72) | 0.288 |
| | Some college | 0.25 (-0.03, 0.54) | 0.081 |
| | Advanced degree | 0.08 (-0.17, 0.32) | 0.548 |
| | *Household income (ref: $75,000–$149,999)* | | |
| | <$35,000 | 1.67 (1.35, 1.99) | **<0.001** |
| | $35,000–$74,999 | 0.46 (0.19, 0.72) | **<0.001** |
| | ≥$150,000 | -0.19 (-0.47, 0.10) | 0.203 |
| | *Smoking status (ref: never)* | | |
| | Former | 0.64 (0.40, 0.87) | **<0.001** |
| | Current | 1.64 (1.15, 2.13) | **<0.001** |
| | *Alcohol use, past year (ref: none)* | | |
| | Monthly or less | -0.05 (-0.36, 0.27) | 0.773 |
| | 2–4 times/month | -0.19 (-0.52, 0.15) | 0.281 |
| | ≥2 times/week | -0.21 (-0.53, 0.12) | 0.209 |
| | BMI, $kg/m^2$ | 0.07 (0.05, 0.09) | **<0.001** |
| | *Engagement duration (ref: short-term)* | | |
| | Mid-term | -0.70 (-1.08, -0.32) | **<0.001** |
| | Long-term | -0.42 (-0.66, -0.19) | **<0.001** |
| *SD bedtime* | Intercept | 9.21 (8.44, 9.97) | **<0.001** |
| | SD bedtime (main predictor) | 0.64 (0.53, 0.75) | **<0.001** |

| Predictor | Term | β (95% CI) | p |
| --- | --- | --- | --- |
| | Quantity covariate: Mean TST | -0.02 (-0.13, 0.09) | 0.674 |
| | *Autism status (ref: non-autistic)* | | |
| | Autistic | 1.01 (0.26, 1.75) | **0.008** |
| | Age, years | -0.10 (-0.11, -0.10) | **<0.001** |
| | *Sex at birth (ref: female)* | | |
| | Male | -0.93 (-1.16, -0.70) | **<0.001** |
| | *Race/ethnicity (ref: non-Hispanic White)* | | |
| | Hispanic or Latino | -0.24 (-0.65, 0.16) | 0.232 |
| | Non-Hispanic Black or African American | -1.91 (-2.40, -1.41) | **<0.001** |
| | Non-Hispanic Asian | -0.76 (-1.33, -0.19) | **0.009** |
| | Non-Hispanic, more than one population | -0.45 (-0.97, 0.06) | 0.086 |
| | Another race/ethnicity | 0.43 (-0.46, 1.32) | 0.346 |
| | *Education (ref: college graduate)* | | |
| | High school or less | 0.30 (-0.17, 0.77) | 0.209 |
| | Some college | 0.27 (-0.02, 0.56) | 0.067 |
| | Advanced degree | 0.08 (-0.17, 0.33) | 0.517 |
| | *Household income (ref: $75,000–$149,999)* | | |
| | <$35,000 | 1.79 (1.47, 2.11) | **<0.001** |
| | $35,000–$74,999 | 0.47 (0.20, 0.73) | **<0.001** |
| | ≥$150,000 | -0.20 (-0.49, 0.09) | 0.180 |
| | *Smoking status (ref: never)* | | |
| | Former | 0.63 (0.39, 0.87) | **<0.001** |
| | Current | 1.69 (1.19, 2.19) | **<0.001** |
| | *Alcohol use, past year (ref: none)* | | |
| | Monthly or less | -0.01 (-0.33, 0.31) | 0.931 |
| | 2–4 times/month | -0.23 (-0.57, 0.11) | 0.187 |
| | ≥2 times/week | -0.23 (-0.56, 0.10) | 0.167 |
| | BMI, $kg/m^2$ | 0.08 (0.07, 0.10) | **<0.001** |
| | *Engagement duration (ref: short-term)* | | |
| | Mid-term | -0.58 (-0.96, -0.20) | **0.003** |
| | Long-term | -0.40 (-0.63, -0.16) | **<0.001** |
| *SD wake time* | Intercept | 9.11 (8.35, 9.88) | **<0.001** |
| | SD wake time (main predictor) | 0.62 (0.51, 0.73) | **<0.001** |
| | Quantity covariate: Mean TST | -0.02 (-0.13, 0.09) | 0.757 |
| | *Autism status (ref: non-autistic)* | | |
| | Autistic | 1.00 (0.26, 1.75) | **0.009** |
| | Age, years | -0.10 (-0.11, -0.10) | **<0.001** |
| | *Sex at birth (ref: female)* | | |
| | Male | -0.93 (-1.16, -0.69) | **<0.001** |
| | *Race/ethnicity (ref: non-Hispanic White)* | | |
| | Hispanic or Latino | -0.26 (-0.66, 0.15) | 0.213 |
| | Non-Hispanic Black or African American | -1.91 (-2.40, -1.41) | **<0.001** |

| Predictor | Term | β (95% CI) | p |
| --- | --- | --- | --- |
| | Non-Hispanic Asian | -0.71 (-1.27, -0.14) | **0.015** |
| | Non-Hispanic, more than one population | -0.47 (-0.99, 0.05) | 0.075 |
| | Another race/ethnicity | 0.38 (-0.52, 1.27) | 0.408 |
| | *Education (ref: college graduate)* | | |
| | High school or less | 0.30 (-0.17, 0.78) | 0.205 |
| | Some college | 0.27 (-0.02, 0.56) | 0.065 |
| | Advanced degree | 0.07 (-0.18, 0.32) | 0.580 |
| | *Household income (ref: $75,000–$149,999)* | | |
| | <$35,000 | 1.81 (1.49, 2.14) | **<0.001** |
| | $35,000–$74,999 | 0.47 (0.20, 0.74) | **<0.001** |
| | ≥$150,000 | -0.21 (-0.50, 0.08) | 0.158 |
| | *Smoking status (ref: never)* | | |
| | Former | 0.65 (0.41, 0.89) | **<0.001** |
| | Current | 1.72 (1.23, 2.22) | **<0.001** |
| | *Alcohol use, past year (ref: none)* | | |
| | Monthly or less | 0.00 (-0.32, 0.33) | 0.976 |
| | 2–4 times/month | -0.21 (-0.55, 0.13) | 0.231 |
| | ≥2 times/week | -0.20 (-0.52, 0.13) | 0.234 |
| | BMI, $kg/m^2$ | 0.08 (0.07, 0.10) | **<0.001** |
| | *Engagement duration (ref: short-term)* | | |
| | Mid-term | -0.65 (-1.04, -0.27) | **<0.001** |
| | Long-term | -0.44 (-0.67, -0.20) | **<0.001** |
| *SD sleep midpoint* | Intercept | 9.09 (8.33, 9.86) | **<0.001** |
| | SD sleep midpoint (main predictor) | 0.66 (0.55, 0.77) | **<0.001** |
| | Quantity covariate: Mean TST | 0.00 (-0.11, 0.11) | 0.942 |
| | *Autism status (ref: non-autistic)* | | |
| | Autistic | 1.00 (0.26, 1.75) | **0.008** |
| | Age, years | -0.10 (-0.11, -0.09) | **<0.001** |
| | *Sex at birth (ref: female)* | | |
| | Male | -0.94 (-1.17, -0.71) | **<0.001** |
| | *Race/ethnicity (ref: non-Hispanic White)* | | |
| | Hispanic or Latino | -0.26 (-0.66, 0.14) | 0.207 |
| | Non-Hispanic Black or African American | -1.89 (-2.38, -1.39) | **<0.001** |
| | Non-Hispanic Asian | -0.74 (-1.30, -0.17) | **0.011** |
| | Non-Hispanic, more than one population | -0.47 (-0.99, 0.05) | 0.074 |
| | Another race/ethnicity | 0.38 (-0.51, 1.27) | 0.402 |
| | *Education (ref: college graduate)* | | |
| | High school or less | 0.29 (-0.18, 0.76) | 0.226 |
| | Some college | 0.26 (-0.03, 0.55) | 0.080 |
| | Advanced degree | 0.08 (-0.17, 0.33) | 0.517 |
| | *Household income (ref: $75,000–$149,999)* | | |
| | <$35,000 | 1.79 (1.46, 2.11) | **<0.001** |

| Predictor | Term | β (95% CI) | p |
|---|---|---|---|
| | $35,000–$74,999 | 0.45 (0.19, 0.72) | **<0.001** |
| | ≥$150,000 | -0.20 (-0.49, 0.09) | 0.174 |
| | *Smoking status (ref: never)* | | |
| | Former | 0.63 (0.39, 0.87) | **<0.001** |
| | Current | 1.69 (1.19, 2.18) | **<0.001** |
| | *Alcohol use, past year (ref: none)* | | |
| | Monthly or less | -0.01 (-0.33, 0.30) | 0.927 |
| | 2–4 times/month | -0.23 (-0.57, 0.11) | 0.186 |
| | ≥2 times/week | -0.22 (-0.55, 0.10) | 0.178 |
| | BMI, $kg/m^2$ | 0.08 (0.07, 0.10) | **<0.001** |
| | *Engagement duration (ref: short-term)* | | |
| | Mid-term | -0.62 (-1.00, -0.23) | **0.002** |
| | Long-term | -0.44 (-0.68, -0.21) | **<0.001** |

*One model per predictor. β per 1-SD higher value (predictor and quantity covariate), per year (age), per $kg/m^2$ (BMI), or vs. the reference category. Engagement duration: short-term ≤180, mid-term 181–365, long-term >365 days. Bold, $p < 0.05$. $N = 8,669$. BMI = body mass index; CI = confidence interval; MVPA = moderate-to-vigorous physical activity; PHQ-9 = Patient Health Questionnaire-9; SD = standard deviation; TST = total sleep time.*

### Supplementary Table S4. Full Model Coefficients (Logistic Regression, Depression Caseness)

| Predictor | Term | OR (95% CI) | p |
| --- | --- | --- | --- |
| *Mean daily steps* | Intercept | 1.37 (0.92, 2.04) | 0.119 |
| | Mean daily steps (main predictor) | 0.74 (0.69, 0.80) | **<0.001** |
| | *Autism status (ref: non-autistic)* | | |
| | Autistic | 1.61 (1.09, 2.33) | **0.014** |
| | Age, years | 0.96 (0.95, 0.96) | **<0.001** |
| | *Sex at birth (ref: female)* | | |
| | Male | 0.76 (0.66, 0.87) | **<0.001** |
| | *Race/ethnicity (ref: non-Hispanic White)* | | |
| | Hispanic or Latino | 0.99 (0.80, 1.21) | 0.907 |
| | Non-Hispanic Black or African American | 0.53 (0.40, 0.71) | **<0.001** |
| | Non-Hispanic Asian | 0.70 (0.50, 0.97) | **0.034** |
| | Non-Hispanic, more than one population | 0.79 (0.60, 1.02) | 0.079 |
| | Another race/ethnicity | 1.55 (0.97, 2.44) | 0.060 |
| | *Education (ref: college graduate)* | | |
| | High school or less | 1.31 (1.03, 1.66) | **0.025** |
| | Some college | 1.16 (0.99, 1.35) | 0.065 |
| | Advanced degree | 0.98 (0.85, 1.13) | 0.792 |
| | *Household income (ref: $75,000–$149,999)* | | |
| | <$35,000 | 1.81 (1.53, 2.13) | **<0.001** |
| | $35,000–$74,999 | 1.15 (0.99, 1.34) | 0.068 |
| | ≥$150,000 | 0.90 (0.74, 1.08) | 0.241 |
| | *Smoking status (ref: never)* | | |
| | Former | 1.35 (1.17, 1.54) | **<0.001** |
| | Current | 1.68 (1.33, 2.12) | **<0.001** |
| | *Alcohol use, past year (ref: none)* | | |
| | Monthly or less | 0.94 (0.80, 1.12) | 0.507 |
| | 2–4 times/month | 0.82 (0.68, 0.99) | **0.036** |
| | ≥2 times/week | 0.76 (0.63, 0.91) | **0.003** |
| | BMI, $kg/m^2$ | 1.03 (1.02, 1.03) | **<0.001** |
| | *Engagement duration (ref: short-term)* | | |
| | Mid-term | 0.93 (0.75, 1.14) | 0.475 |
| | Long-term | 0.92 (0.81, 1.05) | 0.231 |
| *Mean MVPA, min/day* | Intercept | 1.02 (0.69, 1.51) | 0.923 |
| | Mean MVPA, min/day (main predictor) | 0.83 (0.77, 0.90) | **<0.001** |
| | *Autism status (ref: non-autistic)* | | |
| | Autistic | 1.66 (1.13, 2.40) | **0.008** |
| | Age, years | 0.96 (0.95, 0.96) | **<0.001** |
| | *Sex at birth (ref: female)* | | |
| | Male | 0.78 (0.67, 0.90) | **<0.001** |
| | *Race/ethnicity (ref: non-Hispanic White)* | | |

| Predictor | Term | OR (95% CI) | p |
| --- | --- | --- | --- |
| | Hispanic or Latino | 0.96 (0.78, 1.18) | 0.715 |
| | Non-Hispanic Black or African American | 0.52 (0.39, 0.69) | **<0.001** |
| | Non-Hispanic Asian | 0.71 (0.51, 0.97) | **0.037** |
| | Non-Hispanic, more than one population | 0.79 (0.60, 1.03) | 0.086 |
| | Another race/ethnicity | 1.51 (0.95, 2.37) | 0.077 |
| | *Education (ref: college graduate)* | | |
| | High school or less | 1.28 (1.01, 1.62) | **0.040** |
| | Some college | 1.16 (1.00, 1.35) | 0.056 |
| | Advanced degree | 0.98 (0.85, 1.14) | 0.816 |
| | *Household income (ref: $75,000–$149,999)* | | |
| | <$35,000 | 1.89 (1.60, 2.22) | **<0.001** |
| | $35,000–$74,999 | 1.17 (1.01, 1.36) | **0.040** |
| | ≥$150,000 | 0.89 (0.74, 1.06) | 0.200 |
| | *Smoking status (ref: never)* | | |
| | Former | 1.35 (1.18, 1.54) | **<0.001** |
| | Current | 1.72 (1.36, 2.16) | **<0.001** |
| | *Alcohol use, past year (ref: none)* | | |
| | Monthly or less | 0.94 (0.79, 1.11) | 0.452 |
| | 2–4 times/month | 0.80 (0.66, 0.96) | **0.019** |
| | ≥2 times/week | 0.73 (0.61, 0.88) | **0.001** |
| | BMI, $kg/m^2$ | 1.03 (1.02, 1.04) | **<0.001** |
| | *Engagement duration (ref: short-term)* | | |
| | Mid-term | 0.89 (0.72, 1.10) | 0.286 |
| | Long-term | 0.88 (0.77, 1.01) | 0.065 |
| *Mean sedentary, min/day* | Intercept | 1.34 (0.90, 2.00) | 0.150 |
| | Mean sedentary, min/day (main predictor) | 1.21 (1.14, 1.29) | **<0.001** |
| | *Autism status (ref: non-autistic)* | | |
| | Autistic | 1.65 (1.13, 2.39) | **0.009** |
| | Age, years | 0.95 (0.95, 0.96) | **<0.001** |
| | *Sex at birth (ref: female)* | | |
| | Male | 0.68 (0.59, 0.78) | **<0.001** |
| | *Race/ethnicity (ref: non-Hispanic White)* | | |
| | Hispanic or Latino | 0.95 (0.77, 1.17) | 0.632 |
| | Non-Hispanic Black or African American | 0.49 (0.37, 0.65) | **<0.001** |
| | Non-Hispanic Asian | 0.66 (0.47, 0.90) | **0.012** |
| | Non-Hispanic, more than one population | 0.77 (0.58, 1.00) | 0.054 |
| | Another race/ethnicity | 1.48 (0.93, 2.32) | 0.091 |
| | *Education (ref: college graduate)* | | |
| | High school or less | 1.36 (1.07, 1.71) | **0.012** |
| | Some college | 1.18 (1.01, 1.38) | **0.034** |
| | Advanced degree | 0.96 (0.83, 1.11) | 0.617 |
| | *Household income (ref: $75,000–$149,999)* | | |

| Predictor | Term | OR (95% CI) | p |
| --- | --- | --- | --- |
| | <$35,000 | 1.85 (1.57, 2.18) | **<0.001** |
| | $35,000–$74,999 | 1.16 (1.00, 1.35) | 0.053 |
| | ≥$150,000 | 0.87 (0.72, 1.05) | 0.147 |
| | *Smoking status (ref: never)* | | |
| | Former | 1.36 (1.19, 1.56) | **<0.001** |
| | Current | 1.72 (1.37, 2.17) | **<0.001** |
| | *Alcohol use, past year (ref: none)* | | |
| | Monthly or less | 0.94 (0.79, 1.11) | 0.468 |
| | 2–4 times/month | 0.80 (0.66, 0.96) | **0.017** |
| | ≥2 times/week | 0.74 (0.61, 0.89) | **0.002** |
| | BMI, $kg/m^2$ | 1.03 (1.02, 1.04) | **<0.001** |
| | *Engagement duration (ref: short-term)* | | |
| | Mid-term | 0.89 (0.72, 1.10) | 0.292 |
| | Long-term | 0.89 (0.78, 1.01) | 0.081 |
| *Mean first activity* | Intercept | 1.20 (0.80, 1.79) | 0.370 |
| | Mean first activity (main predictor) | 1.18 (1.12, 1.25) | **<0.001** |
| | Quantity covariate: Mean daily steps | 0.79 (0.73, 0.85) | **<0.001** |
| | *Autism status (ref: non-autistic)* | | |
| | Autistic | 1.64 (1.11, 2.37) | **0.011** |
| | Age, years | 0.96 (0.95, 0.96) | **<0.001** |
| | *Sex at birth (ref: female)* | | |
| | Male | 0.74 (0.64, 0.86) | **<0.001** |
| | *Race/ethnicity (ref: non-Hispanic White)* | | |
| | Hispanic or Latino | 0.98 (0.80, 1.21) | 0.868 |
| | Non-Hispanic Black or African American | 0.52 (0.39, 0.70) | **<0.001** |
| | Non-Hispanic Asian | 0.68 (0.49, 0.94) | **0.023** |
| | Non-Hispanic, more than one population | 0.79 (0.60, 1.03) | 0.085 |
| | Another race/ethnicity | 1.56 (0.97, 2.45) | 0.058 |
| | *Education (ref: college graduate)* | | |
| | High school or less | 1.32 (1.04, 1.67) | **0.021** |
| | Some college | 1.14 (0.98, 1.33) | 0.095 |
| | Advanced degree | 0.98 (0.85, 1.14) | 0.817 |
| | *Household income (ref: $75,000–$149,999)* | | |
| | <$35,000 | 1.73 (1.46, 2.04) | **<0.001** |
| | $35,000–$74,999 | 1.14 (0.98, 1.32) | 0.102 |
| | ≥$150,000 | 0.90 (0.74, 1.08) | 0.252 |
| | *Smoking status (ref: never)* | | |
| | Former | 1.34 (1.17, 1.54) | **<0.001** |
| | Current | 1.70 (1.35, 2.15) | **<0.001** |
| | *Alcohol use, past year (ref: none)* | | |
| | Monthly or less | 0.94 (0.80, 1.12) | 0.501 |
| | 2–4 times/month | 0.82 (0.68, 0.99) | **0.042** |

| Predictor | Term | OR (95% CI) | p |
| --- | --- | --- | --- |
| | ≥2 times/week | 0.75 (0.62, 0.91) | **0.003** |
| | BMI, $kg/m^2$ | 1.03 (1.02, 1.03) | **<0.001** |
| | *Engagement duration (ref: short-term)* | | |
| | Mid-term | 0.93 (0.76, 1.15) | 0.523 |
| | Long-term | 0.93 (0.81, 1.06) | 0.283 |
| *Mean peak activity* | Intercept | 1.26 (0.84, 1.88) | 0.269 |
| | Mean peak activity (main predictor) | 1.08 (1.01, 1.16) | **0.018** |
| | Quantity covariate: Mean daily steps | 0.76 (0.70, 0.81) | **<0.001** |
| | *Autism status (ref: non-autistic)* | | |
| | Autistic | 1.61 (1.09, 2.33) | **0.014** |
| | Age, years | 0.96 (0.95, 0.96) | **<0.001** |
| | *Sex at birth (ref: female)* | | |
| | Male | 0.75 (0.65, 0.86) | **<0.001** |
| | *Race/ethnicity (ref: non-Hispanic White)* | | |
| | Hispanic or Latino | 0.98 (0.80, 1.21) | 0.881 |
| | Non-Hispanic Black or African American | 0.53 (0.39, 0.70) | **<0.001** |
| | Non-Hispanic Asian | 0.69 (0.50, 0.96) | **0.028** |
| | Non-Hispanic, more than one population | 0.78 (0.59, 1.02) | 0.071 |
| | Another race/ethnicity | 1.54 (0.96, 2.41) | 0.067 |
| | *Education (ref: college graduate)* | | |
| | High school or less | 1.32 (1.04, 1.67) | **0.021** |
| | Some college | 1.16 (0.99, 1.35) | 0.060 |
| | Advanced degree | 0.98 (0.85, 1.13) | 0.772 |
| | *Household income (ref: $75,000–$149,999)* | | |
| | <$35,000 | 1.80 (1.53, 2.13) | **<0.001** |
| | $35,000–$74,999 | 1.15 (0.99, 1.34) | 0.067 |
| | ≥$150,000 | 0.90 (0.74, 1.08) | 0.249 |
| | *Smoking status (ref: never)* | | |
| | Former | 1.34 (1.17, 1.54) | **<0.001** |
| | Current | 1.68 (1.33, 2.11) | **<0.001** |
| | *Alcohol use, past year (ref: none)* | | |
| | Monthly or less | 0.94 (0.79, 1.12) | 0.482 |
| | 2–4 times/month | 0.81 (0.67, 0.98) | **0.031** |
| | ≥2 times/week | 0.75 (0.62, 0.91) | **0.003** |
| | BMI, $kg/m^2$ | 1.03 (1.02, 1.03) | **<0.001** |
| | *Engagement duration (ref: short-term)* | | |
| | Mid-term | 0.93 (0.75, 1.14) | 0.481 |
| | Long-term | 0.92 (0.81, 1.05) | 0.215 |
| *SD daily steps* | Intercept | 1.29 (0.87, 1.93) | 0.204 |
| | SD daily steps (main predictor) | 1.22 (1.12, 1.33) | **<0.001** |
| | Quantity covariate: Mean daily steps | 0.64 (0.57, 0.70) | **<0.001** |
| | *Autism status (ref: non-autistic)* | | |

| Predictor | Term | OR (95% CI) | p |
| --- | --- | --- | --- |
| | Autistic | 1.60 (1.09, 2.32) | **0.014** |
| | Age, years | 0.96 (0.95, 0.96) | **<0.001** |
| | *Sex at birth (ref: female)* | | |
| | Male | 0.74 (0.64, 0.85) | **<0.001** |
| | *Race/ethnicity (ref: non-Hispanic White)* | | |
| | Hispanic or Latino | 0.99 (0.80, 1.21) | 0.902 |
| | Non-Hispanic Black or African American | 0.53 (0.39, 0.70) | **<0.001** |
| | Non-Hispanic Asian | 0.68 (0.48, 0.93) | **0.019** |
| | Non-Hispanic, more than one population | 0.78 (0.59, 1.01) | 0.065 |
| | Another race/ethnicity | 1.55 (0.97, 2.42) | 0.062 |
| | *Education (ref: college graduate)* | | |
| | High school or less | 1.32 (1.04, 1.67) | **0.023** |
| | Some college | 1.15 (0.99, 1.34) | 0.073 |
| | Advanced degree | 0.98 (0.84, 1.13) | 0.750 |
| | *Household income (ref: $75,000–$149,999)* | | |
| | <$35,000 | 1.77 (1.50, 2.09) | **<0.001** |
| | $35,000–$74,999 | 1.14 (0.98, 1.33) | 0.085 |
| | ≥$150,000 | 0.89 (0.74, 1.07) | 0.223 |
| | *Smoking status (ref: never)* | | |
| | Former | 1.35 (1.18, 1.54) | **<0.001** |
| | Current | 1.69 (1.34, 2.13) | **<0.001** |
| | *Alcohol use, past year (ref: none)* | | |
| | Monthly or less | 0.94 (0.79, 1.12) | 0.478 |
| | 2–4 times/month | 0.81 (0.67, 0.98) | **0.026** |
| | ≥2 times/week | 0.75 (0.62, 0.90) | **0.002** |
| | BMI, $kg/m^2$ | 1.03 (1.02, 1.04) | **<0.001** |
| | *Engagement duration (ref: short-term)* | | |
| | Mid-term | 0.90 (0.73, 1.11) | 0.348 |
| | Long-term | 0.90 (0.78, 1.02) | 0.103 |
| *SD MVPA, min/day* | Intercept | 1.03 (0.70, 1.53) | 0.866 |
| | SD MVPA, min/day (main predictor) | 1.10 (0.99, 1.23) | 0.084 |
| | Quantity covariate: Mean MVPA, min/day | 0.76 (0.67, 0.86) | **<0.001** |
| | *Autism status (ref: non-autistic)* | | |
| | Autistic | 1.66 (1.13, 2.40) | **0.008** |
| | Age, years | 0.96 (0.95, 0.96) | **<0.001** |
| | *Sex at birth (ref: female)* | | |
| | Male | 0.76 (0.66, 0.89) | **<0.001** |
| | *Race/ethnicity (ref: non-Hispanic White)* | | |
| | Hispanic or Latino | 0.96 (0.78, 1.17) | 0.672 |
| | Non-Hispanic Black or African American | 0.52 (0.38, 0.69) | **<0.001** |
| | Non-Hispanic Asian | 0.70 (0.50, 0.97) | **0.034** |
| | Non-Hispanic, more than one population | 0.79 (0.60, 1.02) | 0.079 |

| Predictor | Term | OR (95% CI) | p |
| --- | --- | --- | --- |
| | Another race/ethnicity | 1.52 (0.95, 2.38) | 0.072 |
| | *Education (ref: college graduate)* | | |
| | High school or less | 1.27 (1.00, 1.60) | **0.048** |
| | Some college | 1.15 (0.99, 1.34) | 0.069 |
| | Advanced degree | 0.99 (0.85, 1.14) | 0.857 |
| | *Household income (ref: $75,000–$149,999)* | | |
| | <$35,000 | 1.88 (1.60, 2.22) | **<0.001** |
| | $35,000–$74,999 | 1.17 (1.01, 1.36) | **0.041** |
| | ≥$150,000 | 0.89 (0.74, 1.07) | 0.208 |
| | *Smoking status (ref: never)* | | |
| | Former | 1.35 (1.17, 1.54) | **<0.001** |
| | Current | 1.70 (1.35, 2.15) | **<0.001** |
| | *Alcohol use, past year (ref: none)* | | |
| | Monthly or less | 0.93 (0.79, 1.10) | 0.410 |
| | 2–4 times/month | 0.79 (0.66, 0.95) | **0.014** |
| | ≥2 times/week | 0.73 (0.60, 0.88) | **<0.001** |
| | BMI, $kg/m^2$ | 1.03 (1.02, 1.04) | **<0.001** |
| | *Engagement duration (ref: short-term)* | | |
| | Mid-term | 0.89 (0.72, 1.09) | 0.261 |
| | Long-term | 0.88 (0.77, 1.00) | 0.052 |
| *SD sedentary, min/day* | Intercept | 1.38 (0.92, 2.07) | 0.115 |
| | SD sedentary, min/day (main predictor) | 1.25 (1.19, 1.33) | **<0.001** |
| | Quantity covariate: Mean sedentary, min/day | 1.23 (1.15, 1.31) | **<0.001** |
| | *Autism status (ref: non-autistic)* | | |
| | Autistic | 1.67 (1.13, 2.42) | **0.008** |
| | Age, years | 0.96 (0.95, 0.96) | **<0.001** |
| | *Sex at birth (ref: female)* | | |
| | Male | 0.68 (0.59, 0.78) | **<0.001** |
| | *Race/ethnicity (ref: non-Hispanic White)* | | |
| | Hispanic or Latino | 0.96 (0.78, 1.17) | 0.672 |
| | Non-Hispanic Black or African American | 0.49 (0.36, 0.65) | **<0.001** |
| | Non-Hispanic Asian | 0.66 (0.47, 0.91) | **0.013** |
| | Non-Hispanic, more than one population | 0.79 (0.60, 1.03) | 0.084 |
| | Another race/ethnicity | 1.50 (0.94, 2.35) | 0.081 |
| | *Education (ref: college graduate)* | | |
| | High school or less | 1.31 (1.03, 1.65) | **0.028** |
| | Some college | 1.16 (0.99, 1.35) | 0.061 |
| | Advanced degree | 0.98 (0.85, 1.14) | 0.820 |
| | *Household income (ref: $75,000–$149,999)* | | |
| | <$35,000 | 1.82 (1.54, 2.15) | **<0.001** |
| | $35,000–$74,999 | 1.14 (0.98, 1.33) | 0.084 |
| | ≥$150,000 | 0.87 (0.72, 1.05) | 0.142 |

| Predictor | Term | OR (95% CI) | p |
| --- | --- | --- | --- |
| | *Smoking status (ref: never)* | | |
| | Former | 1.36 (1.19, 1.56) | **<0.001** |
| | Current | 1.68 (1.33, 2.11) | **<0.001** |
| | *Alcohol use, past year (ref: none)* | | |
| | Monthly or less | 0.93 (0.78, 1.10) | 0.376 |
| | 2–4 times/month | 0.78 (0.65, 0.95) | **0.011** |
| | ≥2 times/week | 0.74 (0.61, 0.89) | **0.001** |
| | BMI, $kg/m^2$ | 1.03 (1.02, 1.04) | **<0.001** |
| | *Engagement duration (ref: short-term)* | | |
| | Mid-term | 0.83 (0.67, 1.02) | 0.080 |
| | Long-term | 0.90 (0.78, 1.02) | 0.101 |
| *SD first activity* | Intercept | 1.37 (0.92, 2.05) | 0.119 |
| | SD first activity (main predictor) | 1.27 (1.20, 1.34) | **<0.001** |
| | Quantity covariate: Mean daily steps | 0.76 (0.71, 0.82) | **<0.001** |
| | *Autism status (ref: non-autistic)* | | |
| | Autistic | 1.63 (1.10, 2.36) | **0.012** |
| | Age, years | 0.96 (0.95, 0.96) | **<0.001** |
| | *Sex at birth (ref: female)* | | |
| | Male | 0.72 (0.63, 0.83) | **<0.001** |
| | *Race/ethnicity (ref: non-Hispanic White)* | | |
| | Hispanic or Latino | 0.96 (0.78, 1.18) | 0.730 |
| | Non-Hispanic Black or African American | 0.48 (0.35, 0.64) | **<0.001** |
| | Non-Hispanic Asian | 0.69 (0.49, 0.95) | **0.026** |
| | Non-Hispanic, more than one population | 0.77 (0.59, 1.01) | 0.061 |
| | Another race/ethnicity | 1.52 (0.95, 2.39) | 0.076 |
| | *Education (ref: college graduate)* | | |
| | High school or less | 1.28 (1.01, 1.63) | **0.039** |
| | Some college | 1.10 (0.94, 1.29) | 0.226 |
| | Advanced degree | 0.99 (0.86, 1.15) | 0.913 |
| | *Household income (ref: $75,000–$149,999)* | | |
| | <$35,000 | 1.70 (1.44, 2.01) | **<0.001** |
| | $35,000–$74,999 | 1.11 (0.96, 1.30) | 0.170 |
| | ≥$150,000 | 0.89 (0.74, 1.07) | 0.228 |
| | *Smoking status (ref: never)* | | |
| | Former | 1.33 (1.16, 1.53) | **<0.001** |
| | Current | 1.59 (1.25, 2.00) | **<0.001** |
| | *Alcohol use, past year (ref: none)* | | |
| | Monthly or less | 0.95 (0.80, 1.13) | 0.536 |
| | 2–4 times/month | 0.84 (0.70, 1.02) | 0.078 |
| | ≥2 times/week | 0.79 (0.65, 0.96) | **0.015** |
| | BMI, $kg/m^2$ | 1.02 (1.01, 1.03) | **<0.001** |
| | *Engagement duration (ref: short-term)* | | |

| Predictor | Term | OR (95% CI) | p |
| --- | --- | --- | --- |
| | Mid-term | 0.90 (0.73, 1.11) | 0.346 |
| | Long-term | 0.89 (0.78, 1.02) | 0.101 |
| *SD peak activity* | Intercept | 1.30 (0.87, 1.93) | 0.203 |
| | SD peak activity (main predictor) | 1.10 (1.03, 1.17) | **0.004** |
| | Quantity covariate: Mean daily steps | 0.75 (0.69, 0.80) | **<0.001** |
| | *Autism status (ref: non-autistic)* | | |
| | Autistic | 1.61 (1.09, 2.33) | **0.014** |
| | Age, years | 0.96 (0.95, 0.96) | **<0.001** |
| | *Sex at birth (ref: female)* | | |
| | Male | 0.75 (0.65, 0.86) | **<0.001** |
| | *Race/ethnicity (ref: non-Hispanic White)* | | |
| | Hispanic or Latino | 0.96 (0.78, 1.18) | 0.732 |
| | Non-Hispanic Black or African American | 0.51 (0.38, 0.68) | **<0.001** |
| | Non-Hispanic Asian | 0.68 (0.49, 0.94) | **0.022** |
| | Non-Hispanic, more than one population | 0.77 (0.59, 1.01) | 0.061 |
| | Another race/ethnicity | 1.53 (0.96, 2.40) | 0.069 |
| | *Education (ref: college graduate)* | | |
| | High school or less | 1.33 (1.05, 1.68) | **0.019** |
| | Some college | 1.16 (0.99, 1.35) | 0.064 |
| | Advanced degree | 0.98 (0.85, 1.13) | 0.794 |
| | *Household income (ref: $75,000–$149,999)* | | |
| | <$35,000 | 1.81 (1.53, 2.13) | **<0.001** |
| | $35,000–$74,999 | 1.15 (0.99, 1.34) | 0.073 |
| | ≥$150,000 | 0.89 (0.74, 1.07) | 0.201 |
| | *Smoking status (ref: never)* | | |
| | Former | 1.34 (1.17, 1.54) | **<0.001** |
| | Current | 1.66 (1.32, 2.09) | **<0.001** |
| | *Alcohol use, past year (ref: none)* | | |
| | Monthly or less | 0.94 (0.79, 1.11) | 0.473 |
| | 2–4 times/month | 0.82 (0.68, 0.99) | **0.035** |
| | ≥2 times/week | 0.76 (0.63, 0.92) | **0.005** |
| | BMI, $kg/m^2$ | 1.02 (1.02, 1.03) | **<0.001** |
| | *Engagement duration (ref: short-term)* | | |
| | Mid-term | 0.92 (0.75, 1.14) | 0.458 |
| | Long-term | 0.92 (0.80, 1.05) | 0.191 |
| *Mean TST* | Intercept | 1.11 (0.75, 1.65) | 0.604 |
| | Mean TST (main predictor) | 0.93 (0.88, 0.99) | **0.024** |
| | *Autism status (ref: non-autistic)* | | |
| | Autistic | 1.66 (1.13, 2.40) | **0.008** |
| | Age, years | 0.96 (0.95, 0.96) | **<0.001** |
| | *Sex at birth (ref: female)* | | |
| | Male | 0.67 (0.58, 0.77) | **<0.001** |

| Predictor | Term | OR (95% CI) | p |
| --- | --- | --- | --- |
| | *Race/ethnicity (ref: non-Hispanic White)* | | |
| | Hispanic or Latino | 0.94 (0.76, 1.15) | 0.526 |
| | Non-Hispanic Black or African American | 0.49 (0.37, 0.66) | **<0.001** |
| | Non-Hispanic Asian | 0.68 (0.49, 0.94) | **0.021** |
| | Non-Hispanic, more than one population | 0.77 (0.59, 1.01) | 0.061 |
| | Another race/ethnicity | 1.49 (0.93, 2.33) | 0.086 |
| | *Education (ref: college graduate)* | | |
| | High school or less | 1.28 (1.01, 1.62) | **0.039** |
| | Some college | 1.17 (1.00, 1.36) | **0.047** |
| | Advanced degree | 0.98 (0.84, 1.13) | 0.747 |
| | *Household income (ref: $75,000–$149,999)* | | |
| | <$35,000 | 1.90 (1.61, 2.24) | **<0.001** |
| | $35,000–$74,999 | 1.18 (1.01, 1.37) | **0.032** |
| | ≥$150,000 | 0.88 (0.73, 1.05) | 0.164 |
| | *Smoking status (ref: never)* | | |
| | Former | 1.36 (1.19, 1.56) | **<0.001** |
| | Current | 1.73 (1.37, 2.17) | **<0.001** |
| | *Alcohol use, past year (ref: none)* | | |
| | Monthly or less | 0.94 (0.79, 1.11) | 0.466 |
| | 2–4 times/month | 0.79 (0.65, 0.95) | **0.012** |
| | ≥2 times/week | 0.72 (0.60, 0.87) | **<0.001** |
| | BMI, $kg/m^2$ | 1.03 (1.03, 1.04) | **<0.001** |
| | *Engagement duration (ref: short-term)* | | |
| | Mid-term | 0.87 (0.71, 1.07) | 0.201 |
| | Long-term | 0.85 (0.75, 0.97) | **0.014** |
| *Mean sleep midpoint* | Intercept | 1.03 (0.69, 1.54) | 0.882 |
| | Mean sleep midpoint (main predictor) | 1.24 (1.17, 1.31) | **<0.001** |
| | Quantity covariate: Mean TST | 0.96 (0.90, 1.02) | 0.180 |
| | *Autism status (ref: non-autistic)* | | |
| | Autistic | 1.68 (1.15, 2.43) | **0.006** |
| | Age, years | 0.96 (0.95, 0.96) | **<0.001** |
| | *Sex at birth (ref: female)* | | |
| | Male | 0.66 (0.58, 0.77) | **<0.001** |
| | *Race/ethnicity (ref: non-Hispanic White)* | | |
| | Hispanic or Latino | 0.93 (0.75, 1.14) | 0.477 |
| | Non-Hispanic Black or African American | 0.48 (0.36, 0.64) | **<0.001** |
| | Non-Hispanic Asian | 0.65 (0.46, 0.89) | **0.010** |
| | Non-Hispanic, more than one population | 0.77 (0.59, 1.01) | 0.061 |
| | Another race/ethnicity | 1.51 (0.94, 2.37) | 0.080 |
| | *Education (ref: college graduate)* | | |
| | High school or less | 1.31 (1.03, 1.66) | **0.024** |
| | Some college | 1.15 (0.99, 1.34) | 0.073 |

| Predictor | Term | OR (95% CI) | p |
| --- | --- | --- | --- |
| | Advanced degree | 0.98 (0.85, 1.13) | 0.775 |
| | *Household income (ref: $75,000–$149,999)* | | |
| | <$35,000 | 1.76 (1.49, 2.08) | **<0.001** |
| | $35,000–$74,999 | 1.15 (0.99, 1.34) | 0.070 |
| | ≥$150,000 | 0.89 (0.74, 1.07) | 0.206 |
| | *Smoking status (ref: never)* | | |
| | Former | 1.35 (1.17, 1.54) | **<0.001** |
| | Current | 1.72 (1.36, 2.17) | **<0.001** |
| | *Alcohol use, past year (ref: none)* | | |
| | Monthly or less | 0.94 (0.79, 1.11) | 0.474 |
| | 2–4 times/month | 0.80 (0.66, 0.97) | **0.021** |
| | ≥2 times/week | 0.73 (0.61, 0.89) | **0.001** |
| | BMI, $kg/m^2$ | 1.03 (1.02, 1.04) | **<0.001** |
| | *Engagement duration (ref: short-term)* | | |
| | Mid-term | 0.89 (0.72, 1.10) | 0.297 |
| | Long-term | 0.87 (0.76, 0.99) | **0.041** |
| *Social jet lag* | Intercept | 1.09 (0.73, 1.63) | 0.675 |
| | Social jet lag (main predictor) | 1.02 (0.97, 1.08) | 0.431 |
| | Quantity covariate: Mean TST | 0.93 (0.88, 0.99) | **0.024** |
| | *Autism status (ref: non-autistic)* | | |
| | Autistic | 1.66 (1.13, 2.39) | **0.008** |
| | Age, years | 0.96 (0.95, 0.96) | **<0.001** |
| | *Sex at birth (ref: female)* | | |
| | Male | 0.67 (0.58, 0.77) | **<0.001** |
| | *Race/ethnicity (ref: non-Hispanic White)* | | |
| | Hispanic or Latino | 0.93 (0.76, 1.14) | 0.506 |
| | Non-Hispanic Black or African American | 0.49 (0.37, 0.65) | **<0.001** |
| | Non-Hispanic Asian | 0.68 (0.49, 0.94) | **0.023** |
| | Non-Hispanic, more than one population | 0.77 (0.59, 1.01) | 0.061 |
| | Another race/ethnicity | 1.49 (0.93, 2.33) | 0.088 |
| | *Education (ref: college graduate)* | | |
| | High school or less | 1.28 (1.01, 1.62) | **0.037** |
| | Some college | 1.17 (1.00, 1.36) | **0.046** |
| | Advanced degree | 0.98 (0.85, 1.13) | 0.753 |
| | *Household income (ref: $75,000–$149,999)* | | |
| | <$35,000 | 1.91 (1.62, 2.25) | **<0.001** |
| | $35,000–$74,999 | 1.18 (1.01, 1.37) | **0.032** |
| | ≥$150,000 | 0.88 (0.73, 1.05) | 0.165 |
| | *Smoking status (ref: never)* | | |
| | Former | 1.36 (1.19, 1.56) | **<0.001** |
| | Current | 1.72 (1.36, 2.17) | **<0.001** |
| | *Alcohol use, past year (ref: none)* | | |

| Predictor | Term | OR (95% CI) | p |
| --- | --- | --- | --- |
| | Monthly or less | 0.94 (0.79, 1.11) | 0.458 |
| | 2–4 times/month | 0.79 (0.65, 0.95) | **0.011** |
| | ≥2 times/week | 0.72 (0.60, 0.87) | **<0.001** |
| | BMI, $kg/m^2$ | 1.03 (1.03, 1.04) | **<0.001** |
| | *Engagement duration (ref: short-term)* | | |
| | Mid-term | 0.87 (0.71, 1.07) | 0.198 |
| | Long-term | 0.85 (0.74, 0.97) | **0.013** |
| *SD TST* | Intercept | 1.37 (0.91, 2.05) | 0.128 |
| | SD TST (main predictor) | 1.45 (1.37, 1.55) | **<0.001** |
| | Quantity covariate: Mean TST | 0.90 (0.85, 0.95) | **<0.001** |
| | *Autism status (ref: non-autistic)* | | |
| | Autistic | 1.64 (1.11, 2.38) | **0.011** |
| | Age, years | 0.96 (0.95, 0.96) | **<0.001** |
| | *Sex at birth (ref: female)* | | |
| | Male | 0.68 (0.59, 0.78) | **<0.001** |
| | *Race/ethnicity (ref: non-Hispanic White)* | | |
| | Hispanic or Latino | 0.92 (0.75, 1.13) | 0.442 |
| | Non-Hispanic Black or African American | 0.45 (0.33, 0.60) | **<0.001** |
| | Non-Hispanic Asian | 0.68 (0.48, 0.93) | **0.020** |
| | Non-Hispanic, more than one population | 0.77 (0.59, 1.01) | 0.062 |
| | Another race/ethnicity | 1.44 (0.89, 2.27) | 0.124 |
| | *Education (ref: college graduate)* | | |
| | High school or less | 1.22 (0.96, 1.55) | 0.097 |
| | Some college | 1.10 (0.94, 1.28) | 0.235 |
| | Advanced degree | 0.99 (0.86, 1.15) | 0.918 |
| | *Household income (ref: $75,000–$149,999)* | | |
| | <$35,000 | 1.72 (1.46, 2.03) | **<0.001** |
| | $35,000–$74,999 | 1.15 (0.99, 1.34) | 0.075 |
| | ≥$150,000 | 0.88 (0.73, 1.06) | 0.184 |
| | *Smoking status (ref: never)* | | |
| | Former | 1.35 (1.17, 1.55) | **<0.001** |
| | Current | 1.61 (1.27, 2.04) | **<0.001** |
| | *Alcohol use, past year (ref: none)* | | |
| | Monthly or less | 0.92 (0.78, 1.10) | 0.352 |
| | 2–4 times/month | 0.83 (0.69, 1.00) | 0.054 |
| | ≥2 times/week | 0.75 (0.62, 0.91) | **0.003** |
| | BMI, $kg/m^2$ | 1.03 (1.02, 1.03) | **<0.001** |
| | *Engagement duration (ref: short-term)* | | |
| | Mid-term | 0.82 (0.66, 1.01) | 0.059 |
| | Long-term | 0.85 (0.74, 0.97) | **0.013** |
| *SD bedtime* | Intercept | 1.15 (0.77, 1.72) | 0.490 |
| | SD bedtime (main predictor) | 1.24 (1.18, 1.31) | **<0.001** |

| Predictor | Term | OR (95% CI) | p |
| --- | --- | --- | --- |
| | Quantity covariate: Mean TST | 0.96 (0.91, 1.02) | 0.227 |
| | *Autism status (ref: non-autistic)* | | |
| | Autistic | 1.66 (1.13, 2.39) | **0.009** |
| | Age, years | 0.96 (0.95, 0.96) | **<0.001** |
| | *Sex at birth (ref: female)* | | |
| | Male | 0.67 (0.58, 0.77) | **<0.001** |
| | *Race/ethnicity (ref: non-Hispanic White)* | | |
| | Hispanic or Latino | 0.92 (0.75, 1.13) | 0.449 |
| | Non-Hispanic Black or African American | 0.45 (0.33, 0.60) | **<0.001** |
| | Non-Hispanic Asian | 0.66 (0.47, 0.91) | **0.014** |
| | Non-Hispanic, more than one population | 0.77 (0.59, 1.00) | 0.057 |
| | Another race/ethnicity | 1.49 (0.93, 2.33) | 0.089 |
| | *Education (ref: college graduate)* | | |
| | High school or less | 1.24 (0.98, 1.57) | 0.073 |
| | Some college | 1.11 (0.95, 1.30) | 0.173 |
| | Advanced degree | 0.99 (0.86, 1.15) | 0.910 |
| | *Household income (ref: $75,000–$149,999)* | | |
| | <$35,000 | 1.81 (1.53, 2.13) | **<0.001** |
| | $35,000–$74,999 | 1.16 (0.99, 1.34) | 0.062 |
| | ≥$150,000 | 0.88 (0.73, 1.05) | 0.157 |
| | *Smoking status (ref: never)* | | |
| | Former | 1.34 (1.17, 1.53) | **<0.001** |
| | Current | 1.65 (1.30, 2.08) | **<0.001** |
| | *Alcohol use, past year (ref: none)* | | |
| | Monthly or less | 0.93 (0.79, 1.11) | 0.427 |
| | 2–4 times/month | 0.81 (0.67, 0.98) | **0.026** |
| | ≥2 times/week | 0.74 (0.62, 0.90) | **0.002** |
| | BMI, $kg/m^2$ | 1.03 (1.02, 1.04) | **<0.001** |
| | *Engagement duration (ref: short-term)* | | |
| | Mid-term | 0.85 (0.69, 1.05) | 0.127 |
| | Long-term | 0.84 (0.74, 0.96) | **0.012** |
| *SD wake time* | Intercept | 1.12 (0.75, 1.66) | 0.593 |
| | SD wake time (main predictor) | 1.26 (1.19, 1.33) | **<0.001** |
| | Quantity covariate: Mean TST | 0.97 (0.91, 1.03) | 0.332 |
| | *Autism status (ref: non-autistic)* | | |
| | Autistic | 1.65 (1.12, 2.39) | **0.009** |
| | Age, years | 0.96 (0.95, 0.96) | **<0.001** |
| | *Sex at birth (ref: female)* | | |
| | Male | 0.67 (0.58, 0.77) | **<0.001** |
| | *Race/ethnicity (ref: non-Hispanic White)* | | |
| | Hispanic or Latino | 0.92 (0.75, 1.13) | 0.421 |
| | Non-Hispanic Black or African American | 0.45 (0.33, 0.60) | **<0.001** |

| Predictor | Term | OR (95% CI) | p |
| --- | --- | --- | --- |
| | Non-Hispanic Asian | 0.68 (0.49, 0.94) | **0.022** |
| | Non-Hispanic, more than one population | 0.77 (0.59, 1.01) | 0.058 |
| | Another race/ethnicity | 1.45 (0.90, 2.27) | 0.115 |
| | *Education (ref: college graduate)* | | |
| | High school or less | 1.25 (0.98, 1.58) | 0.065 |
| | Some college | 1.11 (0.95, 1.30) | 0.181 |
| | Advanced degree | 0.99 (0.85, 1.14) | 0.840 |
| | *Household income (ref: $75,000–$149,999)* | | |
| | <$35,000 | 1.81 (1.54, 2.13) | **<0.001** |
| | $35,000–$74,999 | 1.15 (0.99, 1.34) | 0.065 |
| | ≥$150,000 | 0.87 (0.72, 1.05) | 0.149 |
| | *Smoking status (ref: never)* | | |
| | Former | 1.35 (1.18, 1.55) | **<0.001** |
| | Current | 1.67 (1.32, 2.11) | **<0.001** |
| | *Alcohol use, past year (ref: none)* | | |
| | Monthly or less | 0.94 (0.79, 1.11) | 0.472 |
| | 2–4 times/month | 0.82 (0.68, 0.98) | **0.033** |
| | ≥2 times/week | 0.75 (0.62, 0.91) | **0.003** |
| | BMI, $kg/m^2$ | 1.03 (1.02, 1.04) | **<0.001** |
| | *Engagement duration (ref: short-term)* | | |
| | Mid-term | 0.82 (0.67, 1.01) | 0.071 |
| | Long-term | 0.83 (0.73, 0.95) | **0.006** |
| *SD sleep midpoint* | Intercept | 1.11 (0.74, 1.66) | 0.608 |
| | SD sleep midpoint (main predictor) | 1.28 (1.21, 1.35) | **<0.001** |
| | Quantity covariate: Mean TST | 0.97 (0.91, 1.03) | 0.361 |
| | *Autism status (ref: non-autistic)* | | |
| | Autistic | 1.65 (1.12, 2.39) | **0.009** |
| | Age, years | 0.96 (0.95, 0.96) | **<0.001** |
| | *Sex at birth (ref: female)* | | |
| | Male | 0.66 (0.57, 0.76) | **<0.001** |
| | *Race/ethnicity (ref: non-Hispanic White)* | | |
| | Hispanic or Latino | 0.92 (0.74, 1.13) | 0.412 |
| | Non-Hispanic Black or African American | 0.45 (0.33, 0.60) | **<0.001** |
| | Non-Hispanic Asian | 0.67 (0.48, 0.92) | **0.017** |
| | Non-Hispanic, more than one population | 0.77 (0.58, 1.00) | 0.054 |
| | Another race/ethnicity | 1.46 (0.91, 2.29) | 0.108 |
| | *Education (ref: college graduate)* | | |
| | High school or less | 1.24 (0.98, 1.57) | 0.077 |
| | Some college | 1.10 (0.95, 1.29) | 0.212 |
| | Advanced degree | 0.99 (0.86, 1.15) | 0.927 |
| | *Household income (ref: $75,000–$149,999)* | | |
| | <$35,000 | 1.80 (1.52, 2.12) | **<0.001** |

| Predictor | Term | OR (95% CI) | p |
|---|---|---|---|
| | $35,000–$74,999 | 1.14 (0.98, 1.33) | 0.082 |
| | ≥$150,000 | 0.88 (0.73, 1.05) | 0.161 |
| | *Smoking status (ref: never)* | | |
| | Former | 1.34 (1.17, 1.54) | **<0.001** |
| | Current | 1.64 (1.30, 2.07) | **<0.001** |
| | *Alcohol use, past year (ref: none)* | | |
| | Monthly or less | 0.93 (0.78, 1.10) | 0.404 |
| | 2–4 times/month | 0.81 (0.67, 0.97) | **0.025** |
| | ≥2 times/week | 0.74 (0.62, 0.90) | **0.002** |
| | BMI, $kg/m^2$ | 1.03 (1.02, 1.04) | **<0.001** |
| | *Engagement duration (ref: short-term)* | | |
| | Mid-term | 0.84 (0.68, 1.03) | 0.095 |
| | Long-term | 0.83 (0.73, 0.94) | **0.005** |

*As in Supplementary Table S3, but logistic regression for PHQ-9 ≥ 10. Bold, $p < 0.05$. OR = odds ratio; other abbreviations as in Supplementary Table S3.*

### Supplementary Figure S1. Correlations Among the 17 Wearable-Derived Predictors

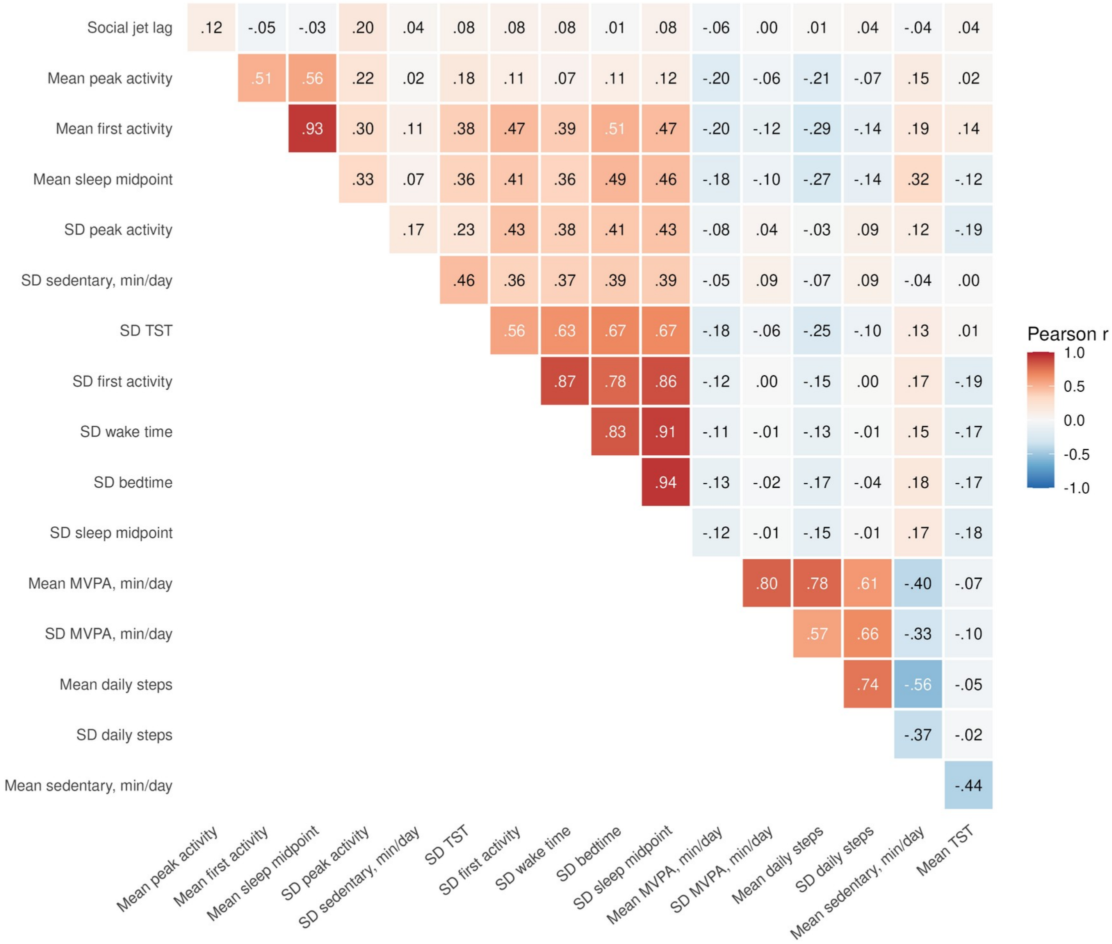



*Pearson correlations (N = 8,669). MVPA = moderate-to-vigorous physical activity; SD = standard deviation; TST = total sleep time.*

#### Supplementary Table S5. LASSO Variable Selection Frequency Across 17 Wearable-Derived Predictors

| Domain | Sub-domain | Predictor | Selected, % of splits |
| --- | --- | --- | --- |
| **Physical Activity** | Quantity | Mean daily steps | **100** |
| | | Mean MVPA, min/day | 0 |
| | | Mean sedentary, min/day | **64** |
| | Timing | Mean first activity | 0 |
| | | Mean peak activity | 0 |
| | Variability | SD daily steps | 0 |
| | | SD MVPA, min/day | 0 |
| | | SD sedentary, min/day | **80** |
| | | SD first activity | **100** |
| | | SD peak activity | 0 |
| **Sleep** | Quantity | Mean TST | 0 |
| | Timing | Mean sleep midpoint | **100** |
| | | Social jet lag | 0 |
| | Variability | SD TST | **100** |
| | | SD bedtime | 0 |
| | | SD wake time | 0 |
| | | SD sleep midpoint | 0 |

*Percentage of 50 repeated splits in which the predictor was selected in at least 5 of 10 cross-validation folds (stratified by autism status) by logistic LASSO for PHQ-9 $\geq 10$, with autism status and the Table 2 covariates unpenalized; $\lambda$ was tuned by inner fivefold cross-validation (AUC, one-standard-error rule). Bold, selected in at least 50% of splits (carried forward to Table 3). Mean held-out AUC = 0.760. N = 8,669. AUC = area under the receiver operating characteristic curve; LASSO = least absolute shrinkage and selection operator; other abbreviations as in Supplementary Table S3.*

### Supplementary Table S6. Generalized Additive Model Selection (GAMSEL) of the 17 Wearable-Derived Predictors

| Domain | Sub-domain | Predictor | Selected, % of splits | Selected as |
| --- | --- | --- | --- | --- |
| **Physical Activity** | Quantity | Mean daily steps | **100** | **Linear** |
| | | Mean MVPA, min/day | 0 | – |
| | | Mean sedentary, min/day | 0 | – |
| | Timing | Mean first activity | 0 | – |
| | | Mean peak activity | 0 | – |
| | Variability | SD daily steps | 0 | – |
| | | SD MVPA, min/day | 0 | – |
| | | SD sedentary, min/day | **98** | **Linear** |
| | | SD first activity | **100** | **Linear** |
| | | SD peak activity | 0 | – |
| **Sleep** | Quantity | Mean TST | 0 | – |
| | Timing | Mean sleep midpoint | **100** | **Linear** |
| | | Social jet lag | 0 | – |
| | Variability | SD TST | **100** | **Linear** |
| | | SD bedtime | 2 | – |
| | | SD wake time | 0 | – |
| | | SD sleep midpoint | 0 | – |

*As in Supplementary Table S5, but with GAMSEL (package default $\gamma = 0.4$), which allowed each predictor to enter as a linear or a non-linear term; covariates were entered as linear terms and penalized. A selected predictor was classified as non-linear if its non-linear term was retained in at least 50% of the fits in which it was selected. Bold, selected in at least 50% of splits. Mean held-out AUC = 0.760. GAMSEL = generalized additive model selection; other abbreviations as in Supplementary Tables S3 and S5.*
